# Ground truth comparison of connectivity methods reveals contradictory directions of seizure propagation

**DOI:** 10.64898/2026.12.08.26369911

**Authors:** Mingkan Shen, Arash Kahrom, Aileen McGonigal, Hamid Karimi − Rouzbahani

## Abstract

Disentangling seizure onset and propagation in drug-resistant focal epilepsy requires reliable, directed connectivity estimates, yet contradictory findings across estimators obscure whether the seizure onset zone (SOZ) acts as a source or sink. We evaluated 13 directed connectivity estimators across simulated seizures with known SOZ ground truth, 56 Hospital of the University of Pennsylvania (HUP) patients, and 10 Mater Hospital stereo-electroencephalography patients using leave-one-patient-out classification of five graph features across six frequency bands. Ground-truth simulations enabled direct benchmarking of estimator accuracy, noise robustness, and directional fidelity—revealing which metrics recover true propagation direction versus opposing or spurious flows. Estimators inferred contradictory SOZ net flow directions both in simulation and within individual patients (e.g., an inverse correlation between ANM and LMFIT across 66 patients, *r* = −0.94). Stronger SOZ–non-SOZ net-flow separation predicted higher classification accuracy regardless of flow direction (*r* = 0.79), with higher frequencies (beta/gamma) outperforming lower bands. Cross-patient validation confirmed generalisability across unseen patients and datasets. Finally, testing whether chronic network reorganisation erodes localisation precision, longer epilepsy duration correlated with lower accuracy ( *r* = −0.30), suggesting progressive network blurring. Estimator choice critically shapes inferred seizure network organisation and clinical biomarker reliability.

## Introduction

For individuals with drug resistant focal epilepsy, resection or ablation of the epileptogenic brain tissue may be considered when the regions involved in seizure generation can be delineated and treated without imposing unacceptable functional risk [1]. When non-invasive investigations provide insufficient localisation, intracranial electroencephalography (iEEG), acquired using stereo-electroencephalography (SEEG) or subdural grid recordings, may be adopted to record activity directly from brain structure suspected to be involved in early seizure organisation [2, 3]. The earliest electrographic changes observed during habitual seizures define the clinically identified seizure onset zone (SOZ). Previous studies have quantified epileptiform activity at individual electrode contacts to support the localisation of epileptogenic tissue [4]. Network analyses provide complementary information that characterise interactions between recording sites [4, 5], in a framework of epilepsy as a network disorder [6]. Quantitative network analysis of iEEG may complement expert interpretation by providing reproducible features for SOZ localisation. Quantitative analysis of iEEG has therefore been increasingly investigated as a means of providing reproducible network features that can complement expert interpretation during presurgical evaluation [1, 7], and lead to better understanding of epileptogenic networks from a neuroscientific perspective [8].

Contemporary models of focal epilepsy describe seizure generation as an emergent property of distributed and time varying neural interactions rather than the activity of a single, isolated cortical site [6, 9]. From this perspective, multichannel iEEG can be represented as a network in which recording contacts constitute the nodes and estimated inter-channel relationships constitute the connections. The resulting network can be examined at multiple organisational levels. Node strength and clustering characterise the immediate connectivity of individual nodes, whereas eccentricity and betweenness centrality describe their accessibility and involvement in network wide communication pathways [6]. Analyses of intracranial data have demonstrated that the spatial and temporal organisation of these networks contains information about epileptogenic tissue and seizure evolution [10]. Connectivity and graph derived features have also been incorporated into classification algorithms to differentiate SOZ contacts from surrounding channels [11]. Network based analysis is particularly relevant during the seizure (ictal) period, when the functional roles of recorded regions may change as seizure activity starts and propagates through the wider network [12].

Pairwise functional connectivity describes statistical relationships between neural signals, but it does not generally establish whether an interaction is preferentially expressed in one direction [13]. Directed connectivity extends this representation by estimating directed relationships between recording sites, allowing each contact to be characterised according to the activity it receives from or directs towards the rest of the network. When directed connectivity estimates are organised as weighted directed graphs, in-strength and out-strength quantify incoming and outgoing connectivity, respectively. Clustering coefficient, eccentricity and betweenness centrality provide complementary descriptions of local organisation, network accessibility and participation in communication pathways. Recent studies have demonstrated that directed connectivity derived centrality features can discriminate SOZ from non-seizure zone (NZ) contacts when incorporated into supervised classification models [14]. Graph based properties derived from intracranial recordings have also shown value for identifying epileptogenic tissue across different frequency ranges [15]. Beyond localisation, separating incoming from outgoing connectivity allows changes in the directional relationship between the SOZ and the surrounding network to be examined as seizure onset approaches [16]. Directed connectivity therefore provides both candidate localisation features and a framework for investigating how directional network organisation contributes to seizure initiation and propagation.

Directionality can be inferred from electrophysiological recordings using several mathematically distinct approaches, meaning that the resulting directed connectivity networks depend on the estimator selected. Different methods infer directional relationships from properties of multivariate time series such as temporal predictability, spectral structure, statistical dependence and information transfer. Their outputs are therefore conditional on the assumptions used to define and estimate directional interaction [17]. In particular, methods based on instantaneous nonlinear distributional asymmetries can behave very differently from estimators grounded in lagged linear predictability and spectral structure—especially when ictal onset alters signal amplitude, noise levels, and multi-channel synchrony across the seizure onset zone [17–19]. Estimation accuracy may also depend on practical analytical choices, including window duration and the level of noise in the observations [20]. This methodological dependence is particularly important for intracranial recordings, where both signal referencing and connectivity measure selection can alter the apparent network topology and its clinical interpretation. For instance, the use of different connectivity methods has contributed to lack of consistency of seizure propagation patterns across studies [4, 21, 22] while some studies support dominant outflow from the SOZ [23–25]; others show the opposite [26–29]; leaving open questions about the spatiotemporal dynamics of epileptic networks. Agreement between directed connectivity methods should therefore not be presumed, even when they are applied to identical recordings. To determine whether a method captures genuine seizure-related organisation or patterns arising primarily from its methodological assumptions, a direct comparison under matched pre-processing, feature construction and validation conditions is required. Crucially, because clinical recordings lack an unambiguous ground truth of true propagation direction and seizure-generating boundaries, evaluating estimators against simulated seizures with known ground truth is essential: only when ground truth is known can we determine which connectivity metrics recover the true direction of propagation and which yield reversed, inconsistent, or noise-distorted estimates. Pairing ground-truth simulations with leave-one-patient-out validation across independent clinical cohorts can further separate estimator-specific biases from network features that generalise across unseen patients.

The information represented by an iEEG network depends not only on the connectivity estimator, but also on the frequency range and graph feature selected for analysis. Frequency specific network quantification is also important because seizure activity is not expressed uniformly across the spectrum [30], potentially leading to band-specific propagation networks. In a direct comparison of ictal SEEG biomarkers, power provided its strongest localisation in the beta and lower gamma ranges, whereas connectivity was most informative within lower and higher gamma activity [31]. Independent evidence from interictal activity (i.e., during resting state between seizures) has also demonstrated elevated gamma band amplitude envelope connectivity within clinically identified SOZ channels, supporting the relevance of high frequency network interactions as a hallmark of epileptogenic networks [32, 33]. Human recordings have also shown that transition from pre-ictal to ictal state involves a dynamic, frequency-specific evolution from spike-associated high frequency oscillations to ictal gamma band discharge [34]. Transforming connectivity estimates into graph features introduces a further analytical choice because strength, clustering, eccentricity and betweenness describe distinct aspects of node organisation rather than interchangeable properties. Consistent with this distinction, individual graph measures derived from high frequency iEEG networks have demonstrated different levels of localisation value [15]. A systematic comparison should therefore apply consistent pre-processing and classification procedures while evaluating the contributions of frequency bands and graph features separately.

Beyond their value for localisation, directed network measures may also serve as candidate biomarkers of the functional organisation of epileptogenic tissue. “Source” and “sink” characterisation distinguishes contacts whose connectivity is dominated by incoming influence from those that exert greater outgoing influence on the surrounding network. Previous iEEG studies have identified increased inward connectivity and distinctive source and sink properties within epileptogenic regions, suggesting that their network roles cannot be determined from local signal magnitude alone [23, 35]. Net directional flow and directional strength nevertheless represent different properties of this organisation. A contact with greater aggregate incoming than outgoing connectivity may still maintain substantial efferent connections that contribute to the recruitment of other regions during seizure propagation. Network derived measures may also capture clinically relevant variation beyond the spatial classification of individual contacts. Because focal epilepsy is a progressive network disorder in which recurrent seizures and chronic network reorganisation can gradually reshape functional connectivity and widen pathological boundaries over time, localisation performance and directional network signatures may vary with disease history [10, 36–38]. Relating directional connectivity and classification accuracy to epilepsy duration—alongside anatomical localisation and peri-ictal reorganisation—therefore tests whether chronic disease progression erodes the distinctiveness of epileptogenic network boundaries or alters how clearly SOZ and NZ roles can be separated across patients.

The previous work of our group [4] compared 13 directed connectivity estimators to test whether the SOZ acts as a sink during interictal periods and as a source during seizures. Several estimators supported this pattern, although the inferred direction varied across methods. The authors also evaluated six node-level graph measures using within-patient cross-validation and found that eccentricity best distinguished SOZ from NZ contacts. However, several key questions remained unanswered. First, frequency-domain estimates were averaged across a broad frequency range, leaving open which specific bands carry the most discriminative information for localisation. Second, without a known ground truth, it remained unclear which estimators recover the true direction of seizure propagation when ground truth is established versus which produce conflicting or inverted flow estimates. Third, because within-patient cross-validation can allow shared patient-specific features to leak across training and test splits [39], it remained untested whether directed connectivity features generalise to discriminate SOZ from NZ contacts in previously unseen patients—and whether chronic epilepsy duration affects how reliably that distinction is captured.

The present study addressed these questions through three objectives. First, we examined how estimator choice, frequency band and graph feature influenced SOZ localisation by evaluating 13 directed connectivity estimators within a common analytical framework. Second, we used two simulated seizure patterns with known ground-truth SOZ labels and propagation dynamics to benchmark SOZ discrimination, noise robustness, and directional accuracy—explicitly identifying which estimators recover true propagation direction versus opposing flows—before applying leave-one-patient-out (LOPO) cross-validation separately in two clinical iEEG cohorts (the open-source Hospital of the University of Pennsylvania (HUP) dataset and an SEEG cohort from Mater Hospital, Brisbane) to test cross-patient generalisation and cross-cohort consistency. Third, we examined how inferred SOZ source or sink profiles varied across estimators, how the magnitude of SOZ–NZ net-flow separation related to classification accuracy, and—motivated by the possibility that chronic network reorganisation alters epileptogenic boundary distinctiveness—whether localisation accuracy and directional connectivity from the most consistently performing estimator relate to epilepsy duration.

## Methods

Figure 1 provides an overview of the analytical framework used to evaluate directed connectivity for SOZ localisation. Following acquisition and pre-processing of simulated and clinical ictal iEEG signals (Figures 1A and B), directional connectivity was estimated across six frequency bands to construct weighted directed connectivity/adjacency matrices (Figure 1C). Five node level graph features were then extracted from each matrix, producing 30 features per channel (Figure 1D). These features were used to discriminate SOZ from NZ contacts using K-nearest-neighbour (KNN) classifiers with LOPO cross validation method (Figure 1E). Discrimination performance was compared across directed connectivity methods, frequency bands and datasets for further directional network and biomarker analyses (Figure 1F). This framework was designed to determine whether directed connectivity derived graph characteristics provide reproducible and clinically relevant biomarkers of the seizure generating network.

**Figure 1.**
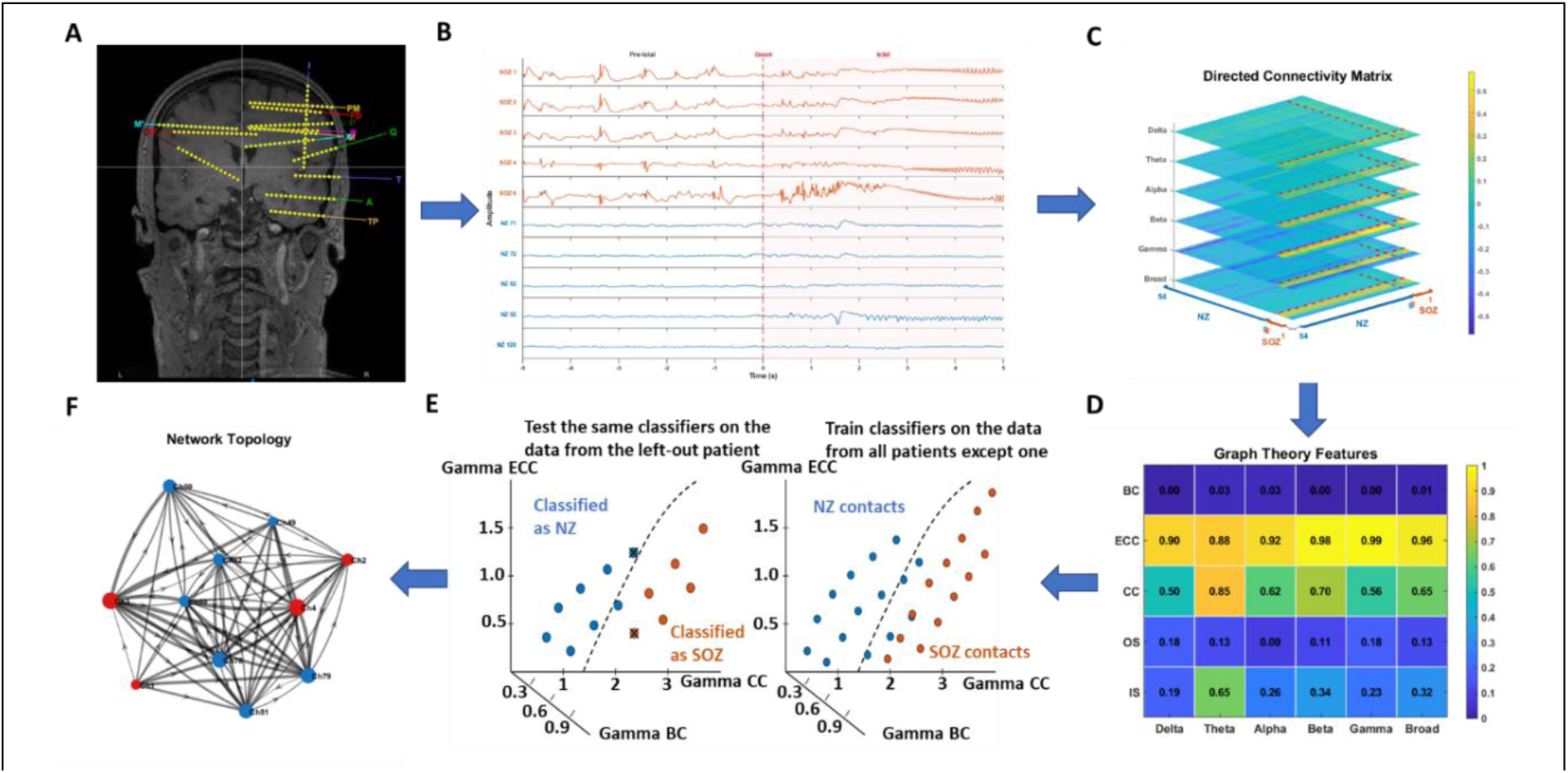
Overview of the analytical workflow for SOZ localisation using directed connectivity derived from ictal iEEG. (A) Intracranial electrode implantation and data acquisition for a sample patient with cingulate SOZ. (B) Sample multichannel iEEG recordings. (C) Estimation of frequency specific directed connectivity matrices across six frequency bands. (D) Extraction of five node level graph features. (E) Classification of SOZ and NZ contacts using a KNN classifier. (F) Directional network and biomarker analyses showing the network topology upon seizure onset for one patient.

### Datasets

#### Simulation Dataset

Two simulation datasets were obtained from the biophysically constrained neural network model of focal seizures developed by Liou et al. [25]. The first dataset, referred to as non-spiking simulation, was generated to represent neocortical tissue as a bounded circular neural field with spatially structured recurrent excitation and inhibition. A transient focal excitatory input initiated self-sustaining seizure activity characterised by the slow outward advancement of the ictal wavefront and the emergence of rapid inward travelling waves within the recruited territory. This dataset generated the prevalent patterns of low voltage fast activity (LVFA) and slow-wave shift [25] while lacking pre-ictal spiking. The second dataset, which was referred to as spiking simulation, was an enhancement of non-spiking simulation. It progressed through pre-ictal, ictal-tonic, ictal-clonic, pre-termination and post-ictal electrographic stages. The two datasets therefore shared the same underlying modelling framework while providing complementary representations of seizure dynamics with the second simulation (i.e., spiking) containing the three most epileptogenic ictal patterns i.e., preictal spiking, LVFA and slow-wave shift [25], and consistent with observed patterns in animal and human focal seizures [40, 41]. Most importantly, the SOZ channels in both simulations were under our control and known to us. Sample signals from the SOZ and NZ channels from these simulations are shown in Figure 2 (A, B).

**Figure 2.**
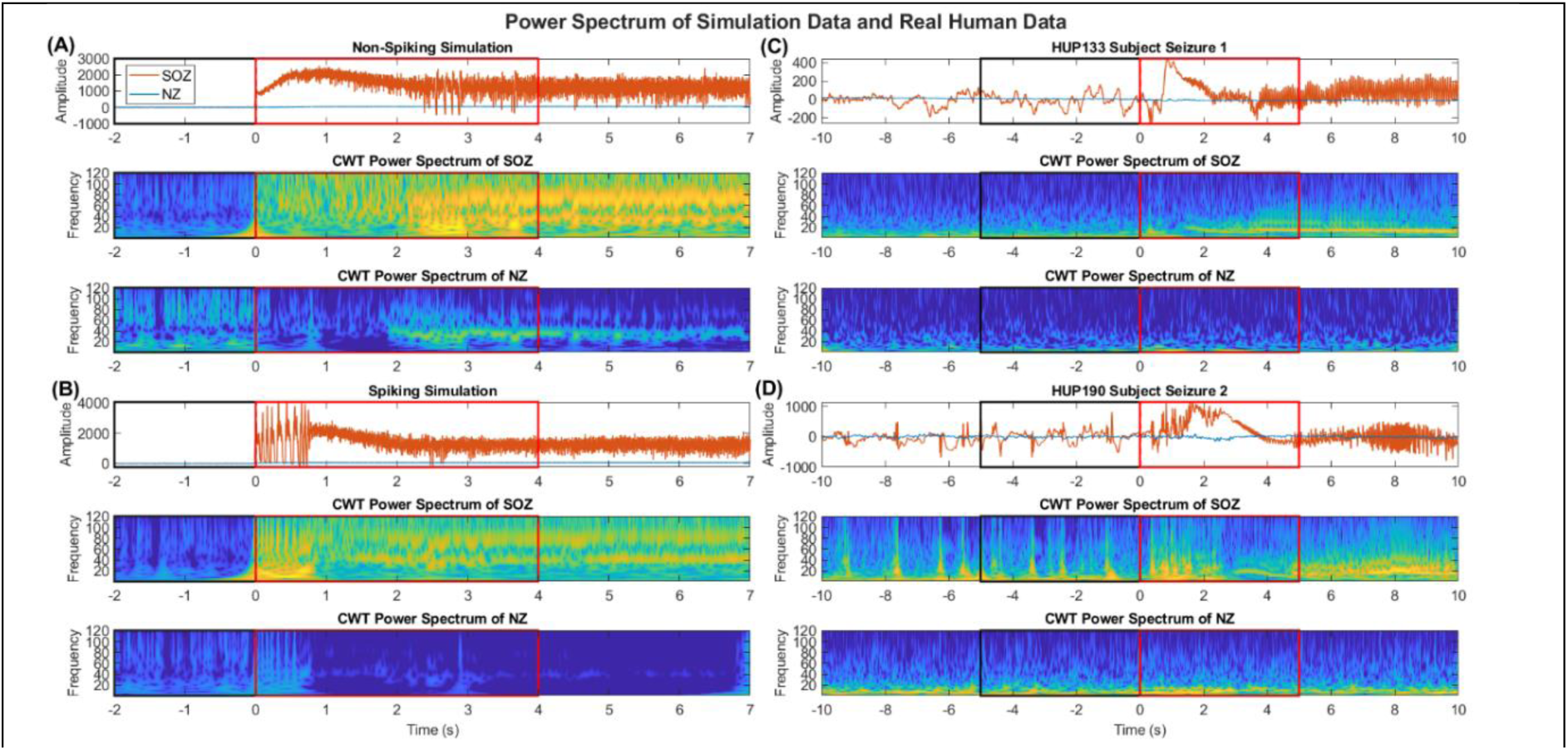
Representative simulated and clinical seizure patterns. (A) Non-spiking simulation. (B) Spiking simulation. (C) Patient *‘HUP133’*. (D) Patient *‘HUP190’*. Blue traces represent contacts within the SOZ and NZ areas, respectively. Black and red boxes indicate the baseline and ictal analysis windows. The corresponding CWT representations are shown below each time domain signal.

#### Open-source iEEG Dataset

Clinical iEEG data were obtained from a multi-centre, open access high-quality labelled dataset comprising 57 individuals who underwent presurgical intracranial monitoring using subdural grids (termed “electrocorticography, (ECoG)”) or SEEG, followed by surgical resection or laser ablation [36, 42]. Patients underwent presurgical evaluation with iEEG for focal, drug-resistant epilepsy, at the HUP. One participant, ‘HUP165’, was excluded because no ictal recordings were available, resulting in a final cohort of 56 patients. Demographic characteristics, surgical outcomes, treatment modalities, implantation approaches, clinical localisations and lesion status are summarised in Table 1. Detailed patient level information is provided in Supplementary Table 1. SOZ contacts were defined according to the clinical annotations provided with the dataset and served as the target class for subsequent analyses. Between one and five ictal recordings were included for each patient, yielding a total of 208 seizures. Contacts designated as unreliable in the source dataset were excluded before signal processing and were not included in any subsequent analysis.

**Table 1.**
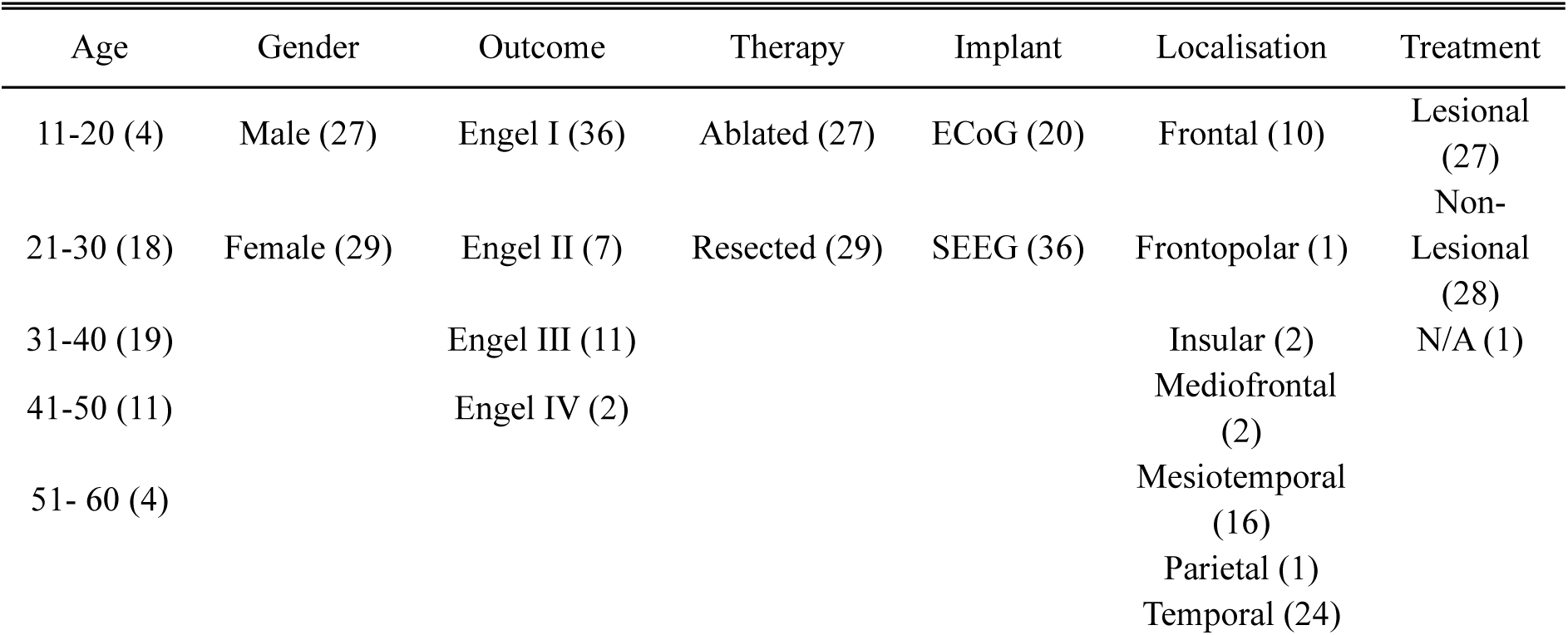
Demographic and clinical characteristics of the HUP dataset included in the analysis.

#### Mater Hospital SEEG Dataset

An independent SEEG dataset comprising 10 individuals with drug resistant focal epilepsy who underwent presurgical monitoring at Mater Hospital was also included to test the generalisability of our findings. SOZ contacts were identified from the clinical SEEG reports based on the earliest electrographic changes observed during habitual seizures and the overall clinical assessment of seizure onset. The clinically identified SOZ regions encompassed unilateral or bilateral mesial temporal structures, lateral temporal regions, insular and opercular regions, the cingulate cortex, parietal regions and occipitotemporal areas. Contacts not clinically classified as belonging to the SOZ were assigned to the NZ group for the present analysis. Summary demographic and clinical characteristics of the Mater dataset are presented in Table 2. More detailed patient level information, including epilepsy duration, seizure onset localisation and the number of seizures analysed, is provided in Supplementary Table 2.

**Table 2.** Demographic and clinical characteristics of the Mater dataset included in the analysis.

| Age | Gender | Outcome | Therapy | Implant | Localisation | Treatment |
|---|---|---|---|---|---|---|
| 11-20 (3) | Male (8) | Engel I (5) | Ablated (3) | SEEG (10) | Frontal (1) | Lesional (7) |
| 21-30 (4) | Female (2) | Engel II (2) | Resected (5) |  | Temporal (6) | Non-Lesional (3) |
| 31-40 (1) |  | Engel III (1) | No Surgery (2) |  | Insulo-opercular (2) |  |
| 41-50 (2) |  | No Surgery (2) |  |  | Multi-lobar (1) |  |

#### Pre-processing

The continuous time outputs of the simulation models were sampled at 500 Hz for subsequent analysis. The original sampling frequency of the HUP recordings varied between 256 and 1024 Hz across patients, whereas the Mater recordings were acquired at 1000 Hz. All clinical recordings were resampled to 500 Hz to provide a consistent temporal resolution across the three datasets. A 60 Hz notch filter was applied to the HUP and a 50 Hz notch filter to the Mater recordings to attenuate narrow band interference from electrical mains and reduce its potential influence on connectivity estimation. The simulation and clinical signals were then processed using a common temporal segmentation framework.

Each recording was divided into overlapping 1.5-second windows with a step size of 0.5 seconds. For the simulation datasets, the baseline interval comprised the 2 seconds preceding seizure onset and the ictal interval comprised the first 4 seconds following onset. For the HUP and Mater datasets, the corresponding intervals comprised the 5 seconds immediately preceding and following seizure onset. Figure 2 presents the two simulation datasets alongside real human seizures selected for their qualitatively comparable temporal and spectral patterns. Non-spiking simulation was paired with a seizure from *‘HUP133’*, whereas spiking simulation was paired with a seizure from *‘HUP190’*. Continuous wavelet transforms (CWT) representations were generated to visualise the spectral evolution of the SOZ and NZ signals.

Different levels of noise were added to the simulation data to evaluate the robustness of the directed connectivity methods. Additive Gaussian white noise was introduced into the simulated signals for three purposes: to approximate the presence of noise in clinical recordings, to reduce potential ceiling effects in classification performance and improve discrimination between methods, and to evaluate the robustness of EC-based localisation to noise [18]. The original simulated signals were retained as a baseline without additional noise. Three target signal-to-noise ratio (SNR) were evaluated: 100, 10 and 0 dB, representing weak, medium and strong noise conditions, respectively. For each channel, signal power was calculated as the mean squared amplitude over the complete 6-s analysis interval. Zero mean Gaussian noise was generated independently across channels and samples, with variance determined as the channel signal power divided by 10*^SNR^*^/10^. Ten distinct noise realisations were generated for each SNR using different reproducible random seeds. Noise was added before sliding window analysis, and the same noisy signals within each realisation were supplied to all 13 directed connectivity estimators to ensure matched comparisons.

#### Directed Connectivity Analysis

Thirteen directed connectivity measures were used to characterise seizure related interactions among the analysed contacts. The methods were grouped into three categories according to their underlying computational principles [4]. Six were classified as information theoretic approaches: Information Geometric Causal Inference (IGCI), Conditional Distribution Similarity Fit (CDS), Regression Error based Causal Inference (RECI), Additive Noise Model (ANM), Causally Conditioned Entropy (CCE) and Directed Information (DI). Linear Model Fit (LMFIT) constituted the time domain category. The frequency domain category comprised spectral Granger Causality (GC), Partial Directed Coherence (PDC), Directed Transfer Function (DTF), Phase Slope Index (PSI), Directed Coherence (DC) and Group Delay (GD). All methods were implemented using the open-source Python package PySpi and incorporated into the MATLAB analysis pipeline. The theoretical foundations, assumptions and comparative characteristics of these methods have been reviewed in detail in our previous work [4].

Six information theoretic and model free methods infer directionality from different statistical asymmetries between paired signals. ANM represents the effect variable as a function of the putative cause with an additive noise component [43]. IGCI evaluates asymmetries in the geometric relationship between the marginal distributions and the causal mechanism [44]. CDS compares conditional distributions across alternative directional models, whereas RECI determines directionality by comparing regression errors obtained in the two possible directions [45, 46]. CCE estimates directional relationships using conditional entropy, and DI quantifies the directed transfer of information between time series [45, 47]. LMFIT estimates directionality by comparing the ability of linear models to represent the relationship between signals under alternative directional formulations [45]. For the six information theoretic methods and LMFIT, the signals were decomposed into predefined frequency bands before connectivity estimation. A fourth order Butterworth bandpass filter was applied in the forward and reverse directions to achieve zero phase filtering. The six frequency ranges were delta at 1-4 Hz, theta at 5-8 Hz, alpha at 9-12 Hz, beta at 13-30 Hz, gamma at 31-100 Hz and broadband at 1-100 Hz. Directed connectivity was estimated independently from the filtered signals within each frequency range, producing one band specific connectivity matrix for each method and analysis window.

For the six information theoretic methods and LMFIT, the signals were decomposed into predefined frequency bands before connectivity estimation. A fourth order Butterworth bandpass filter was applied in the forward and reverse directions to achieve zero phase filtering. Six frequency ranges were examined: delta at 1-4 Hz, theta at 5-8 Hz, alpha at 9-12 Hz, beta at 13-30 Hz, gamma at 31-100 Hz and broadband at 1-100 Hz. Directed connectivity was estimated independently from the filtered signals within each frequency range, producing one band specific connectivity matrix for each method and analysis window.

Six frequency domain methods quantified directionality from complementary properties of the spectral representation of multichannel signals. GC measures the frequency specific improvement in predicting one signal from the past activity of another, thereby extending temporal GC into the frequency domain [48]. PDC is derived from the coefficients of an MVAR model and estimates the direct directional influence of a source signal on a target while accounting for the remaining signals in the multivariate system [19]. Directed DTF uses the MVAR transfer function to describe the frequency dependent transmission of activity between recording sites within the complete network [49]. DC also estimates directional spectral relationships within a multivariate framework, with normalisation used to quantify the relative contribution of individual connections [19]. PSI infers directionality from the sign and consistency of phase differences across neighbouring frequencies, with the phase slope indicating the preferential direction of propagation [50]. GD estimates the temporal delay between signals from the frequency dependent slope of their phase relationship, with the sign of the estimated delay used to assign directionality [51]. GC, PDC, DTF and DC were estimated using an MVAR representation of the simultaneously recorded signals. The model order was fixed at 10 across datasets and patients to maintain a consistent estimation framework. The fitted MVAR coefficients were transformed into the frequency domain, from which the four corresponding connectivity measures were calculated. PSI was derived from frequency dependent phase slopes, whereas GD was obtained from the corresponding temporal delay estimates. The outputs of all six frequency domain methods were subsequently summarised within the predefined delta, theta, alpha, beta, gamma and broadband frequency ranges to produce band specific directed connectivity matrices.

Each method was applied to the analysed SOZ and NZ contacts during the defined pre-ictal and ictal intervals. The resulting weighted directed connectivity matrices were retained separately for each frequency band and subsequently used for graph theoretical feature extraction. Figure 3 presents representative gamma band LMFIT connectivity matrices. The pre-ictal and ictal matrices are shown alongside the corresponding difference matrix, calculated as ictal minus pre-ictal connectivity.

**Figure 3.**
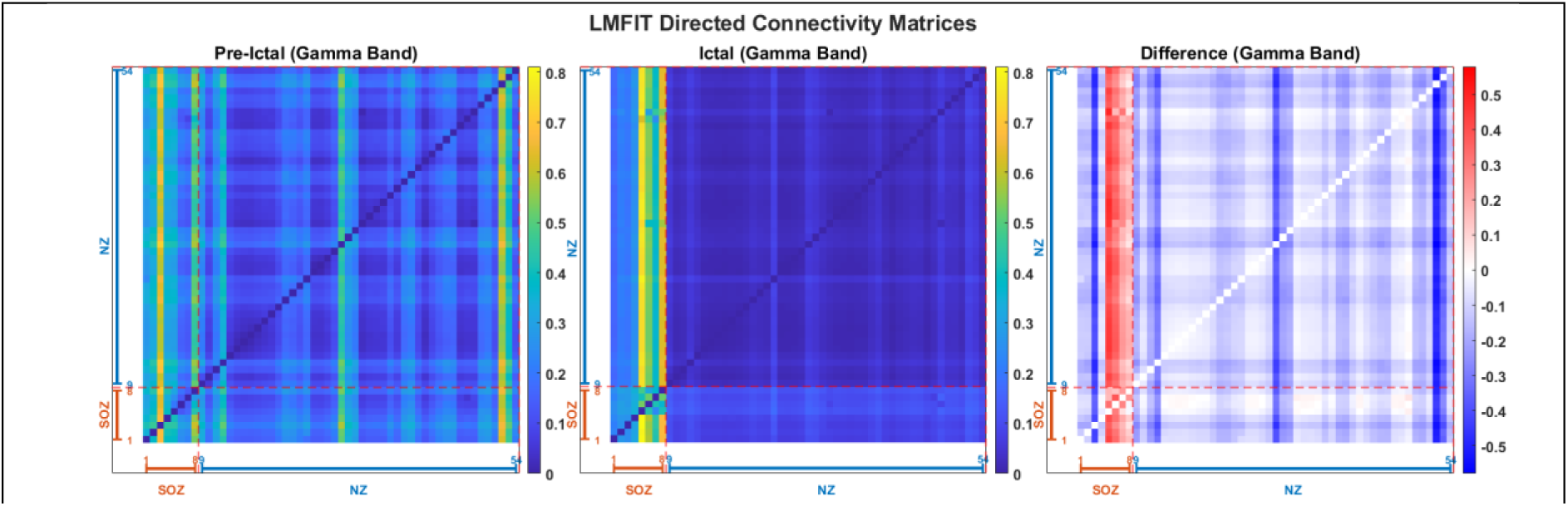
Representative gamma band LMFIT directed connectivity matrices. From left to right, the panels show pre-ictal connectivity, ictal connectivity and the corresponding difference calculated as ictal minus pre-ictal connectivity. Contacts are ordered by their clinical classification, with SOZ contacts followed by NZ contacts, as indicated by the orange and blue group labels, respectively. Red dashed lines indicate the boundary between the two groups. Matrix values represent directed connectivity strength in the pre-ictal and ictal panels.

#### Graph Theory Analysis

Each directed connectivity matrix was represented as a weighted directed graph in which implanted electrode contacts constituted the nodes and estimated effective connections constituted the edges. Five node level graph measures were calculated using the Brain Connectivity Toolbox to characterise complementary aspects of directional connectivity, local organisation and network wide accessibility [52].

In-strength (IS) was defined as the sum of the weights of all connections directed towards a node, whereas out-strength (OS) was defined as the sum of the weights of all connections directed away from that node [52]. IS therefore quantified the total incoming connectivity of each contact, while OS quantified its total outgoing connectivity. Their separate calculation allowed contacts with predominantly receiving or transmitting roles to be distinguished within each directed network. The clustering coefficient (CC) quantified the extent to which the neighbours of a node were interconnected through directed triangular configurations [52, 53]. The weighted directed formulation incorporated both the presence and strength of connections within these local configurations. Higher CC values therefore indicated that a contact was more strongly embedded within a locally interconnected portion of the network. Eccentricity (ECC) was defined as the greatest shortest path distance from a node to any other reachable node in the network [52]. Lower ECC values indicated that all other reachable contacts could be accessed through relatively short paths, whereas higher values indicated reduced network wide accessibility. Betweenness centrality (BC) quantified the proportion of shortest paths between other pairs of nodes that passed through a given contact [52, 54]. Contacts with higher BC therefore occupied a more prominent intermediary position within the shortest path structure of the network.

Together, these measures provided complementary node level descriptions of incoming connectivity, outgoing connectivity, local clustering, network accessibility and intermediary position. For each directed connectivity method, the five measures were calculated separately in the delta, theta, alpha, beta, gamma and broadband networks. This procedure generated a 30 features vector for each electrode contact, comprising five graph measures across six frequency ranges. The resulting feature vectors were used as inputs to the machine learning model for classification of SOZ and NZ contacts.

#### Seizure Onset Zone Classification

Machine learning analyses were conducted for the two simulation datasets and the HUP and Mater clinical datasets. For each dataset and directed connectivity method, every contact was represented by a 30 features vector comprising seizure related changes in five node level graph measures across six frequency bands. A separate KNN classifier was trained for each of the 13 directed connectivity methods using 10 nearest neighbours and Euclidean distance.

Channel level leave one out cross validation was used for the simulation datasets. In each fold, one contact was held out as the test sample and all remaining contacts were used to train the classifier. This procedure was repeated until every simulated contact had been classified once as an independent test sample. LOPO cross validation was used separately for the HUP and Mater datasets. In each fold, all contacts belonging to one patient were held out for testing, while contacts from the remaining patients were combined to train the classifier. This procedure was repeated until every patient had served once as the independent test case. Complete separation at the patient level ensured that no contact from the held-out patient contributed to model training.

Feature standardisation was performed independently within each cross-validation fold. The mean and standard deviation of each feature were estimated exclusively from the training data and subsequently applied to both the training and held-out test data. Class imbalance was addressed using a fold specific misclassification cost matrix. The cost assigned to misclassification of an SOZ contact was defined as the ratio of NZ to SOZ contacts in the corresponding training set, whereas the cost assigned to misclassification of an NZ contact was fixed at one. All standardisation parameters and class dependent costs were therefore determined without access to data from the held-out contact or patient.

## Results

The main aim of this study was to assess the sensitivity, generalisability and behaviour of EC methods in discriminating the areas which are involved in seizure production from those which are not. To that end, classifiers were trained on node-level graph-theoretical metrics extracted from directed connectivity measures and used them to discriminate SOZ and NZ channels. We then used correlation analyses to assess the generalisability of our findings against ground-truth simulations and the clinical HUP, and Mater datasets. Results from the Non-Spiking Simulation are provided in the Supplementary Materials; while qualitatively comparable to the Spiking Simulation, they demonstrated lower predictive concordance with clinical recordings, reflecting the physiological prominence of spiking dynamics in real-world epileptic activity [33].

### Distinct Methods Showed Different Discrimination Power in Simulations

Crucially, while clinical datasets provide essential real-world testing, only ground-truth simulations—where true SOZ identity and propagation dynamics are known—allow us to benchmark each estimator’s true localisation sensitivity and directional fidelity under controlled conditions. Adding zero-mean Gaussian white noise (SNR = 100, 10, and 0 dB for weak, medium, and strong noise, alongside a noise-free baseline) prevented ceiling effects and tested estimator robustness. Connectivity methods varied substantially in noise sensitivity (Figure 4A). In noise-free data, PDC and CCE achieved the highest accuracies (0.93), followed by LMFIT (0.87) and ANM (0.83). While DTF, ANM, DI, and LMFIT remained robust under weak noise, all methods declined markedly under medium and strong noise (Figure 4B), with several dropping to chance. Information-theoretic methods varied under weak noise and degraded under stronger noise, whereas the time-domain LMFIT achieved the highest median accuracy under both medium (0.72) and strong (0.67) noise. The non-spiking simulation yielded similar but noisier patterns (Supplementary Figure 1). Together, these results demonstrate that connectivity estimators differ markedly in their sensitivity to seizure dynamics and noise under controlled ground-truth conditions. Weak-noise results were retained for subsequent analyses to avoid chance- or ceiling-level effects.

**Figure 4.**
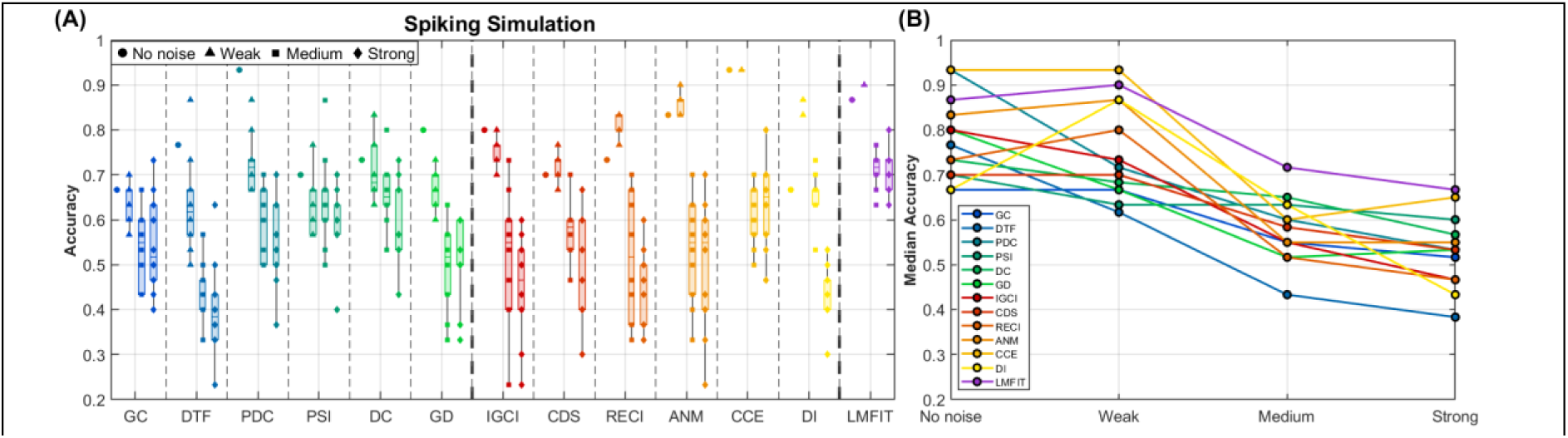
Classification performance of connectivity methods under four noise conditions in the spiking simulation. (A) Distribution of classification accuracies across the directed connectivity methods and noise conditions. Box plots show the variability across 10 independent realisations for each noise condition. (B) Median classification accuracy of each directed connectivity method across the four noise conditions.

### Generalisability of Connectivity Patterns Across Patients, Modalities and Datasets

Next, we tested whether estimator rankings observed in ground-truth simulations generalise to unseen clinical patients using LOPO cross-validation. Holding out entire patients avoids within-patient feature leakage [39] and provides a stringent secondary benchmark of whether directed connectivity captures reproducible SOZ–NZ distinctions across individuals [4, 55].

In the HUP dataset, classification performance varied substantially across connectivity methods (Figure 5A). As in simulations, LMFIT achieved the highest median accuracy of 0.61, which was followed by CCE at 0.60. Among the frequency-domain methods, DTF and PDC achieved median accuracies of 0.59 and 0.57, respectively, whereas GC, PSI, DC and GD performed at chance level. A similar pattern was observed for the Mater dataset, where LMFIT again achieved the highest median accuracy, reaching 0.59 (Figure 5B). DTF, CDS, RECI, ANM and CCE achieved median accuracies of at least 0.55. GC and DC yielded median performance at or below chance level, while the remaining methods showed intermediate performance. Together, these showed a relative advantage for several information-theoretic methods and the time-domain method LMFIT over most frequency-domain methods across the two real datasets.

**Figure 5.**
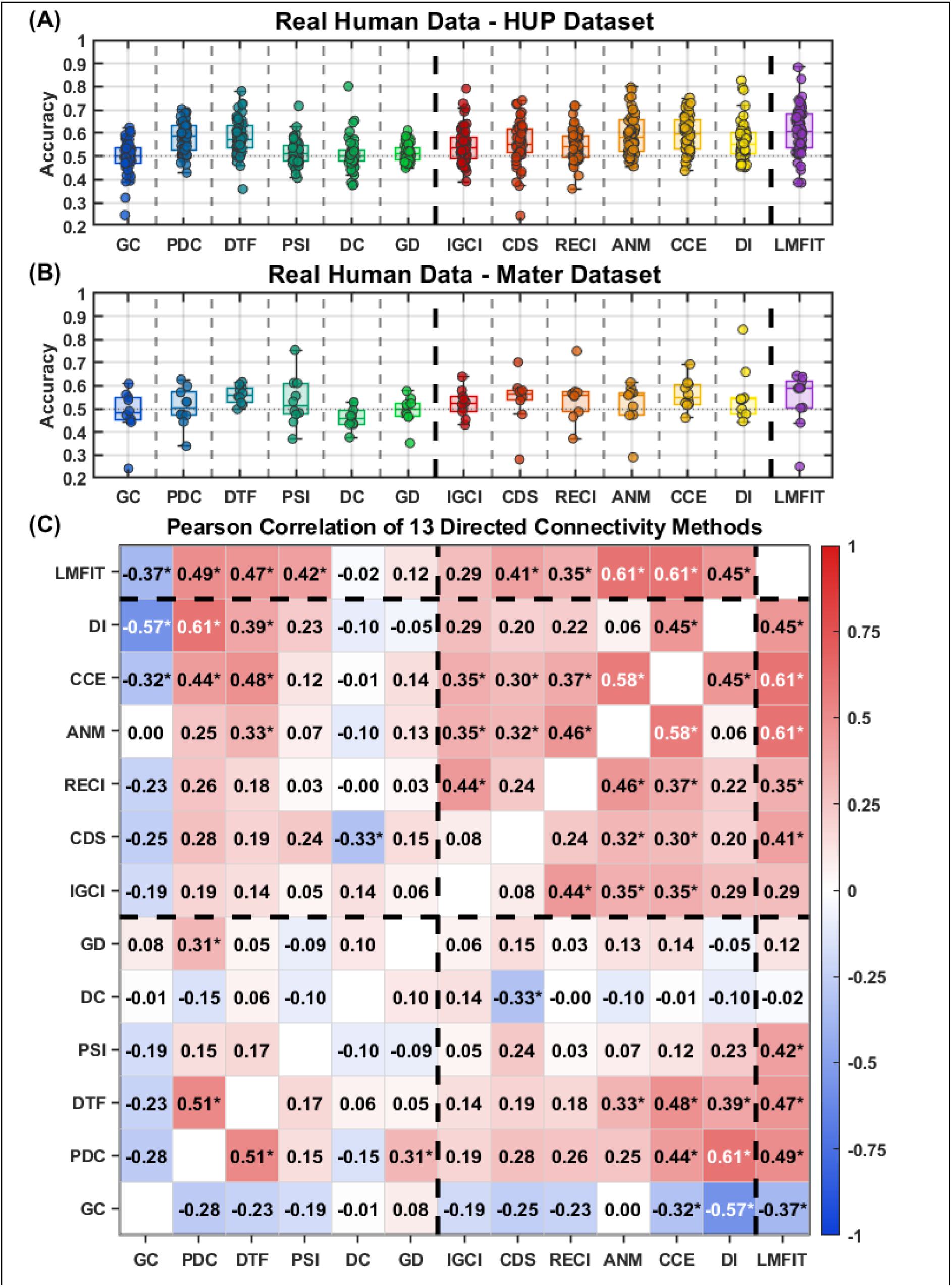
Patient level classification performance and correlations across 13 directed connectivity methods in the real datasets. (A) Accuracy across independently held-out patients in the HUP dataset. (B) Corresponding results for the Mater dataset. Each point represents one independently held-out patient, and the box plots summarise the distribution across patients. (C) Pearson correlations between accuracies across the combined HUP and Mater datasets. Matrix entries show Pearson correlation coefficients. Red and blue cells indicate positive and negative correlations, respectively. Asterisks denote correlations significant after Benjamini–Hochberg false discovery rate correction at an adjusted p < 0.05.

The above results suggested some similarities within mechanically distinct families of connectivity methods (i.e., frequency-domain, information theory based and time-domain methods). However, as the above comparison was qualitative it required a systematic evaluation of (dis)similarity across methods families. To that end, we calculated Pearson correlations between patient-level accuracies across connectivity methods in the combined HUP and Mater datasets (Figure 5C). This analysis not only revealed the (dis)similarity across methods but also showed different levels of consistency within each family of methods. Correlations were mostly positive and higher (p < 0.001; Wilcoxon’s signed rank test) within the information-theoretic methods (mean r =0.31) than within the frequency-domain methods (mean r = 0.03) or between the frequency- and information-theory-based family of methods. This reflects more inter-method consistency within the information-theory methods than frequency-domain methods. LMFIT showed positive significant (p < 0.05) correlations to most methods, except for DC, GD and GC.

Next, to directly assess the generalisability of our results across simulated and real-world datasets we performed a correlation analysis across them at method-level. Results showed positive correlations between the simulation and the real datasets (Figure 6). These results demonstrate significant agreement in the relative performance of the 13 connectivity methods across the simulated and real datasets, establishing the generalisability of our findings across modalities and datasets. The correlations between our non-spiking simulation and HUP and Mater datasets, were positive but non-significant (Supplementary Figure 2), potentially reflecting a less realistic pattern in the generated non-spiking seizure pattern.

**Figure 6.**
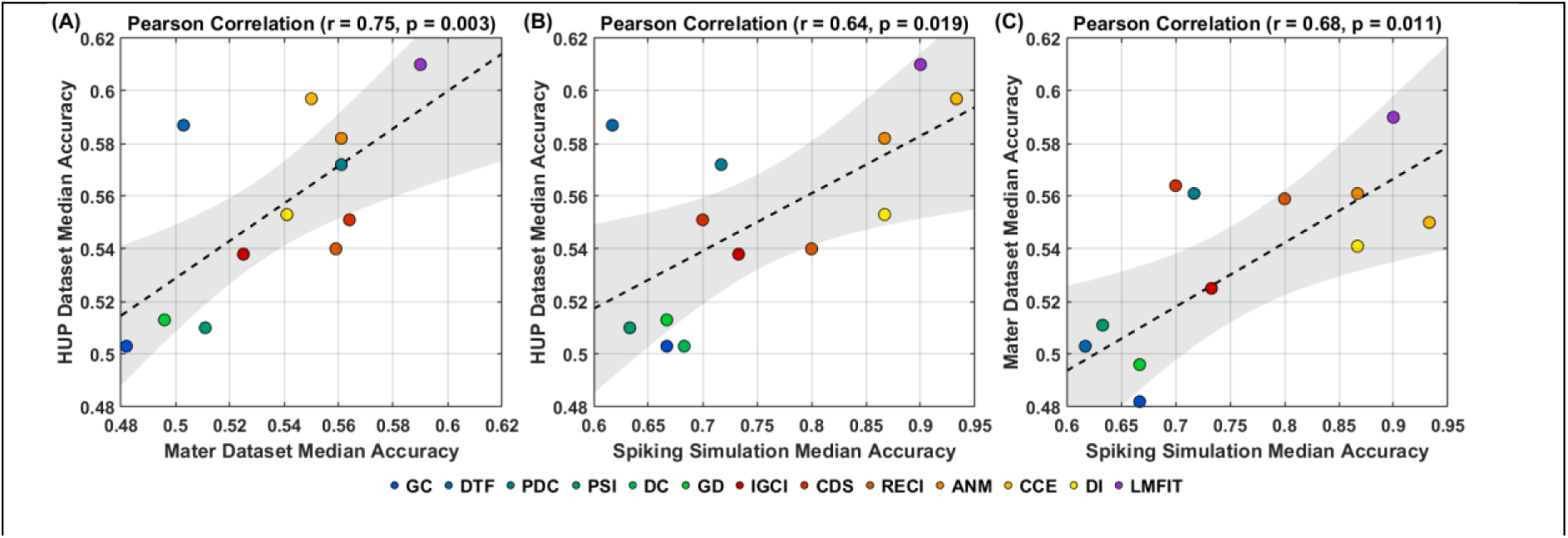
Cross dataset consistency in the classification performance of the 13 directed connectivity methods. (A) Comparison between the Mater and HUP datasets. (B) Comparison between the spiking simulation and the HUP dataset. (C) Comparison between the spiking simulation and the Mater dataset. Each point represents the median balanced accuracy of one directed connectivity method. Dashed lines show the linear regression fits, and shaded regions represent their 95% confidence intervals. Pearson correlation coefficients and p values are reported above each panel.

Together, these findings demonstrate significant concordance between estimator performance in ground-truth simulations and clinical cohorts, supporting cross-patient and cross-dataset generalisability. Information-theoretic methods exhibited both higher accuracy and stronger inter-method consistency across patients than frequency-domain estimators, while the time-domain LMFIT achieved the highest median accuracy across simulations and both clinical cohorts, establishing it as a reliable, noise-resistant benchmark.

### Epileptogenic Networks Are More Discernible in Higher Frequencies

While some visually- and quantitatively-recognised seizure patterns, such as LVFA and spiking activity, modulate higher frequency bands, other seizure onset patterns such as slow-wave shifts modulate lower frequency bands. Therefore, we wondered which frequency bands were most informative in discriminating SOZ from NZ when using directed connectivity methods. To test this, we trained and tested our classifiers in each frequency band separately. Across both the simulated and clinical combined HUP and Mater datasets, classification performance varied across frequency bands, with higher frequencies (beta and gamma bands) consistently outperforming lower frequency bands (delta, theta, and alpha bands). This demonstrated that seizure patterns detectable by directed connectivity methods were dominantly reflected in higher bands. Specifically, in the simulation, beta band achieved the highest overall accuracy followed by gamma (Figures 7(A) and 7(B)), where gamma outperformed delta, theta, and alpha with Bayes factors (BF) of 35,890, 381.2, and 12,880, while beta outperformed them with BFs of 14.88, 8.26, and 110.3, respectively (Figures 7(C) and 7(D)); the evidence for and advantage for beta over gamma was smaller (BF = 4.26). The real datasets exhibited greater separation between bands, with gamma achieving the highest overall performance followed closely by beta and broad band and outperforming delta, theta, and alpha with BF of 1.5×10^8, 7.1×10^6, and 898,319, respectively; beta likewise outperformed delta, theta, and alpha with BF of 1,437, 34.46, and 11.11, while the gamma-versus-beta comparison yielded a BF of 32.84. We also evaluated potential differences between graph theory metrics over others but found no systematic difference between them (Supplementary Text 1 and Supplementary Figure 3). These results support the observation that seizure onset patterns are dominated by higher-frequency patterns, where LVFA is among the most common seizure onset patterns [30].

**Figure 7.**
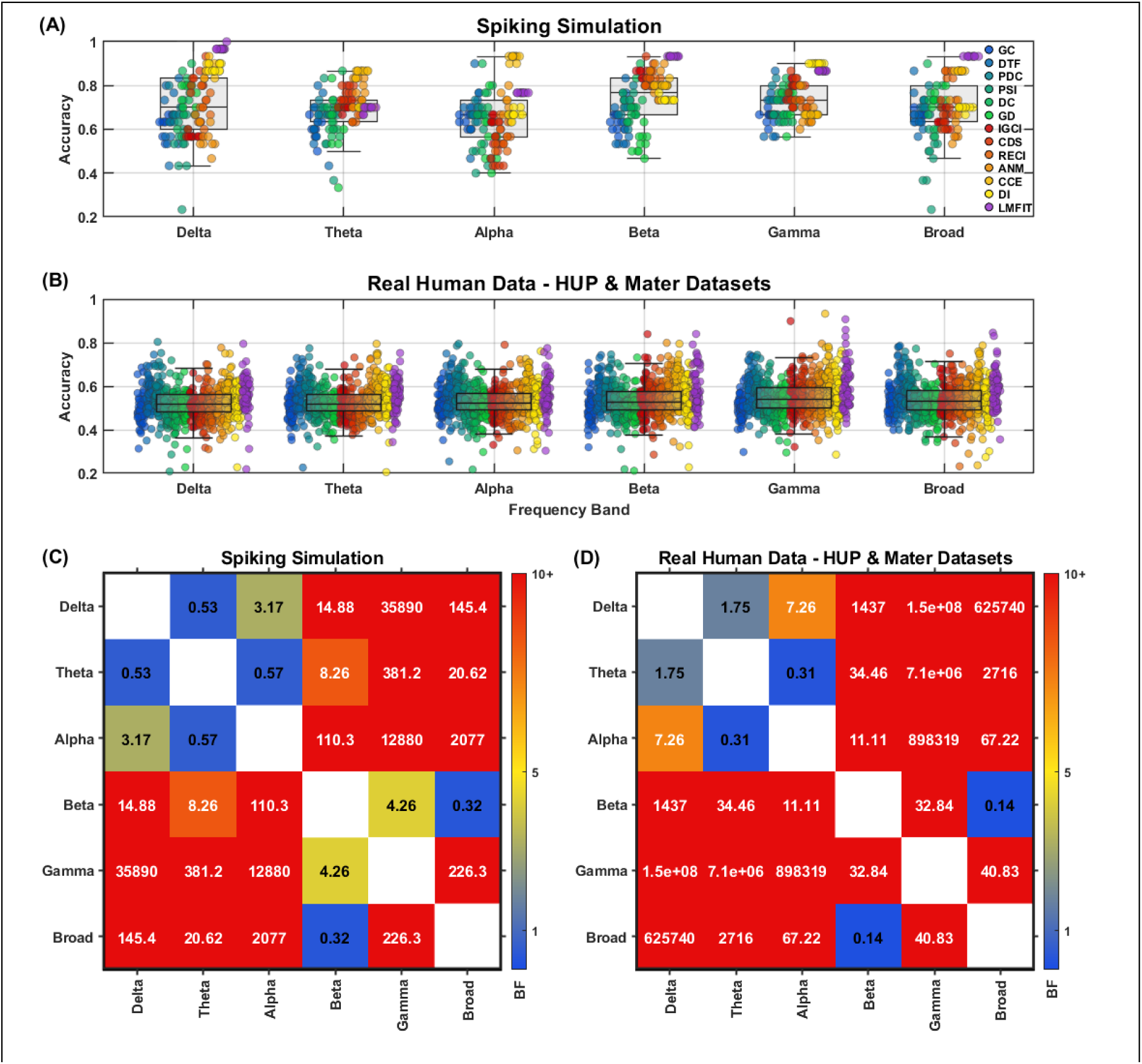
Frequency specific classification performance and pairwise BF comparisons in the simulated and real datasets. (A) Accuracy distributions across frequency bands for the spiking simulation under the weak noise condition. (B) Patient level accuracy distributions across frequency bands for the combined HUP and Mater datasets. Points are coloured according to the directed connectivity method, and box plots summarise performance across methods and observations within each frequency band. (C) Pairwise BF comparisons between frequency bands in the simulation. (D) Corresponding comparisons in the combined real datasets. Each matrix cell reports the BF for the corresponding pairwise comparison.

### Stronger Directional Distinction Is Associated with Better Discernment of SOZ

We next asked whether differences in localisation accuracy across connectivity methods stem from how each estimator infers seizure propagation direction relative to the SOZ. To test this, we computed point-biserial correlations (*r*_PB_) between SOZ status and net directional flow across simulated and combined clinical (HUP and Mater) datasets (Figure 8), where positive coefficients indicate net outflow (source-like SOZ) and negative coefficients indicate net inflow (sink-like SOZ).

**Figure 8.**
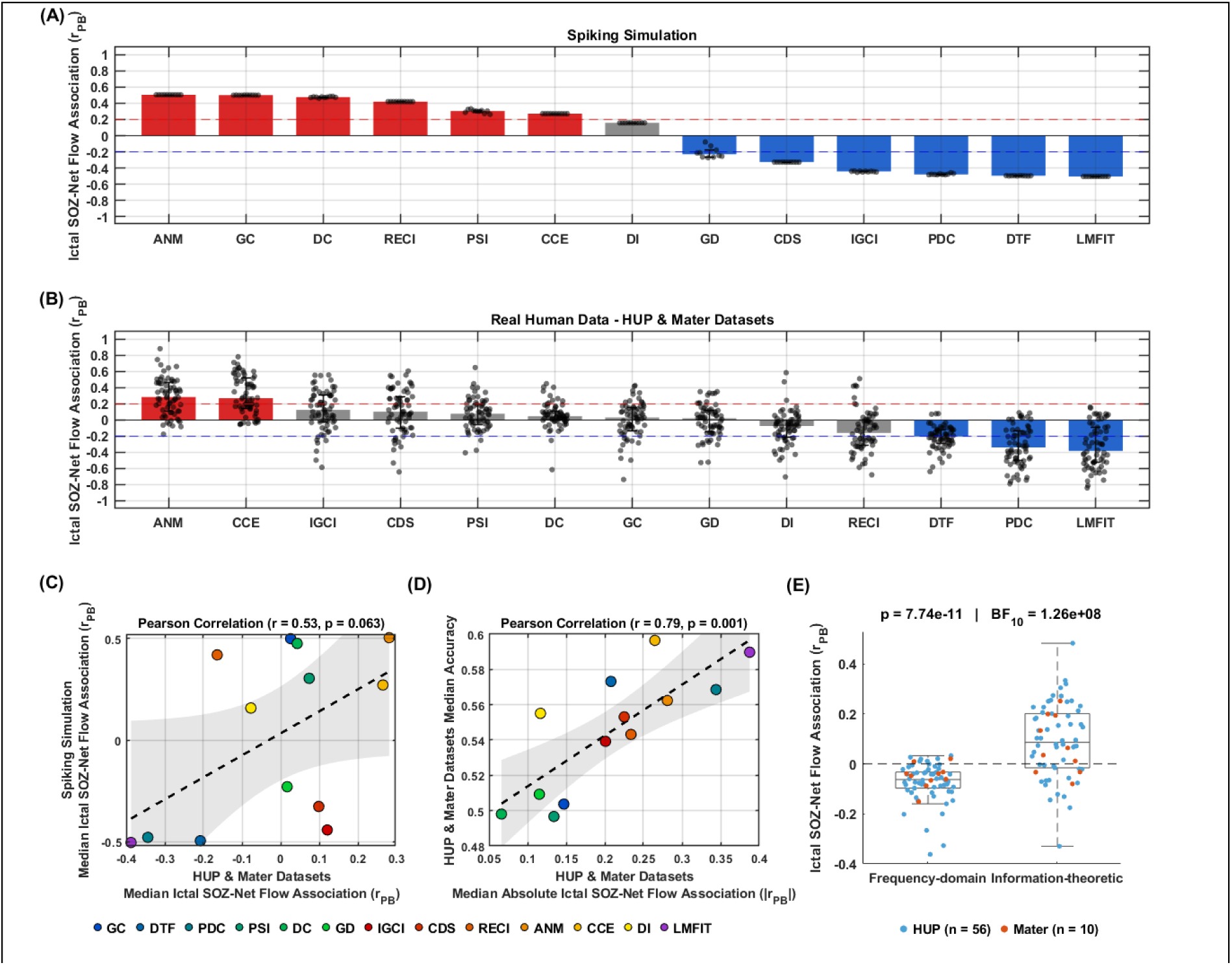
Estimator-dependent ictal directional organisation and its relationship with SOZ localisation performance. (A) Point biserial associations *r_pb_* between SOZ classification and ictal net directional flow across 13 directed connectivity methods in the spiking simulation. (B) Corresponding associations in the combined HUP and Mater datasets. Bars indicate median coefficients, dots represent individual noise realisations in (A) and patients in (B), and error bars indicate the interquartile range. Positive and negative coefficients indicate relatively stronger source-like and sink-like roles of SOZ channels compared with NZ channels, respectively. Red, blue and grey bars indicate median coefficients above 0.20, below −0.20 and between these values; dashed lines mark *r_pb_* = ± 0.20. (C) Relationship between median signed association coefficients in the combined real datasets and the spiking simulation. (D) Relationship between median absolute patient level association coefficients and median accuracy from combined 66-patient LOPO KNN classification. Each point in C and D represents one directed connectivity method. Dashed lines show linear regression fits, shaded regions indicate 95% confidence intervals, and Pearson correlation coefficients and p values are reported above each panel. (E) Comparison of signed ictal SOZ–net flow associations between frequency-domain and information-theoretic methods in the combined HUP and Mater cohorts. For each patient, coefficients were averaged across the six estimators in each family. Each dot represents one patient (HUP in blue and Mater in orange). The horizontal dashed line marks zero. The families were compared using a two-sided paired (t)-test.

Strikingly, estimators yielded contradictory directional profiles on the exact same recordings. In the ground-truth spiking simulation—where true propagation dynamics are known—ANM, GC, DC, RECI, PSI, and CCE inferred dominant SOZ outflow, whereas LMFIT, DTF, PDC, IGCI, and CDS inferred dominant SOZ inflow (Figure 8A; individual noise realisations in Supplementary Figure 4). A similar contradiction emerged in the clinical cohorts: ANM and CCE inferred dominant SOZ outflow, whereas LMFIT, PDC, and DTF inferred dominant SOZ inflow, and remaining methods showed no consistent directional bias (Figure 8B; patient-level distributions in Supplementary Figure 5). Grouping estimators by theoretical family confirmed a systematic divergence: signed ictal SOZ net-flow associations were significantly more positive for information-theoretic methods than for frequency-domain methods (two-sided paired *t*-test, *p* = 7.74 × 10^−11^, BF_10_ = 1.26 × 10^8^; Figure 8E).

Across the 13 estimators, signed directional associations correlated positively between simulation and clinical cohorts (*r* = 0.53, *p* = 0.063; Figure 8C), indicating that contradictory directional inferences are primarily driven by estimator assumptions rather than dataset differences. Crucially, correlating the *magnitude* of directional separation (|*r*_PB_|) with LOPO classification accuracy revealed a strong positive relationship (*r* = 0.79, *p* = 0.001; Figure 8D). Thus, while estimators disagreed—and often reversed—on whether the ground-truth or clinical SOZ acted as a source or sink, methods that captured stronger SOZ–NZ net-flow separation achieved superior localisation accuracy regardless of the inferred flow direction.

Together, these results showed that although different connectivity methods reveal diverse directional flow patterns, those capable of capturing a stronger directional distinction between the seizure onset zone and NZ channels achieve significantly superior localisation performance, regardless of whether the detected flow is inward or outward.

### Detected Directionality of Activity Flow Is Determined by Connectivity Method

While group-level analyses revealed opposing directional profiles across estimators, it remained unclear whether different methods simply shift group averages or directly invert inferred propagation direction within the same individual. To test this, we compared patient-level net-flow associations between LMFIT and ANM—the two estimators exhibiting the strongest inward and outward SOZ flow profiles, respectively (Figure 8B).

Across the 66 HUP and Mater patients, LMFIT produced predominantly negative point-biserial coefficients, characterising SOZ contacts as net sinks receiving incoming connectivity (Figure 9A; similar pre-ictal, Supplementary Figure 6), whereas ANM produced predominantly positive coefficients, characterising SOZ contacts as net sources driving outgoing connectivity (Figure 9C). Illustrating this contradiction within a single patient (HUP088), LMFIT reconstructed the SOZ as a dominant sink (Figure 9B), whereas ANM reconstructed the exact same SOZ contacts as a dominant source (Figure 9D).

**Figure 9.**
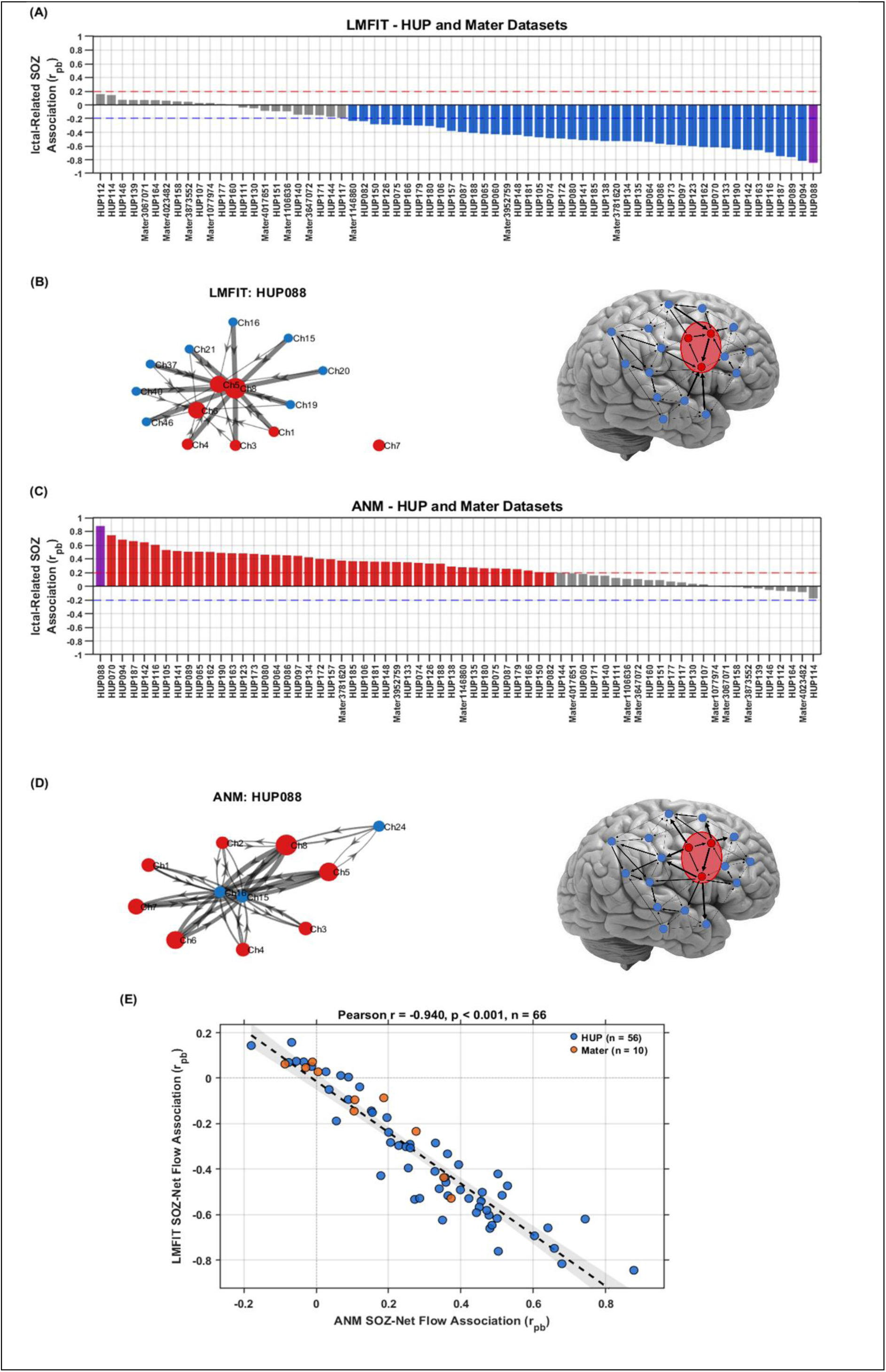
Directional organisation of net activity flow at seizure onset. **(A)** Patient-level point-biserial correlation coefficients (*r_pb_*) between SOZ membership and LMFIT derived ictal net directional flow in the HUP and Mater dataset. Positive and negative coefficients indicate relatively source-like and sink-like SOZ organisation, respectively, compared with NZ channels. Red, blue and grey bars indicate coefficients above 0.20, below −0.20 and within this interval, respectively. The horizontal dashed lines mark these thresholds. The purple bar highlights *‘HUP088’*, which had the most negative LMFIT coefficient. **(B)** The LMFIT-derived network for ‘*HUP088’* (left) and its schematic illustration (right) show sink-like SOZ organisation. Red and blue nodes represent SOZ and NZ channels, respectively, and arrows indicate the direction of connections. **(C)** Patient-level coefficients for ANM in the same cohorts, using the same thresholds and colour conventions as in (A). The purple bar highlights HUP088, which had the most positive ANM coefficient. **(D)** The ANM-derived network for *‘HUP088’* (left) and its schematic illustration (right) show source-like SOZ organisation, using the same node colours as in (B). **(E)** Pearson correlation analysis between LMFIT and ANM directional association coefficients across 66 patients. The dashed line shows the linear regression fit, and the shaded area represents the 95% confidence interval.

Correlating signed LMFIT and ANM coefficients across all 66 patients confirmed a strong inverse relationship (*r* = −0.940, *p* < 0.001; Figure 9E): patients exhibiting stronger source-like SOZ profiles under ANM simultaneously exhibited stronger sink-like profiles under LMFIT. Rather than reflecting minor shifts in group-level bias, these findings prove that different connectivity estimators systematically invert inferred seizure flow direction within individual patients, underscoring that source/sink interpretations are strictly estimator-dependent.

Taken together, these findings demonstrate that the inferred directional organisation of SOZ channels depend strongly on the connectivity estimator. LMFIT predominantly represented SOZ channels as net sinks, whereas ANM predominantly represented them as sources. We showed that these opposite patterns were observed at individual patient level rather than being driven by general trends. The strong inverse relationship between their patient-level coefficients indicates closely related variations expressed in opposite directional orientations, reinforcing the need to interpret source-like and sink-like roles in relation to the method used.

### Epileptogenic Networks Become Less Discernible Over Time

Finally, because chronic focal epilepsy can progressively remodel functional networks and blur pathological boundaries over time [10, 37, 38], we tested whether disease duration or other clinical variables modulated SOZ–NZ separability. Epilepsy duration correlated negatively with LOPO classification accuracy (*r* = −0.30, *p* = 0.027; Figure 10), demonstrating that SOZ and NZ contacts become harder to distinguish as time since diagnosis increases— consistent with progressive network reorganisation [10, 37, 38], and poorer surgical outcomes in long-standing epilepsy [56]. No significant associations emerged between accuracy and SOZ location, surgical outcome, sex, lesion status, recording modality, or handedness (Supplementary Figure 7), while ANM accuracy showed only a weak trend with duration (Supplementary Figure 8).

**Figure 10.**
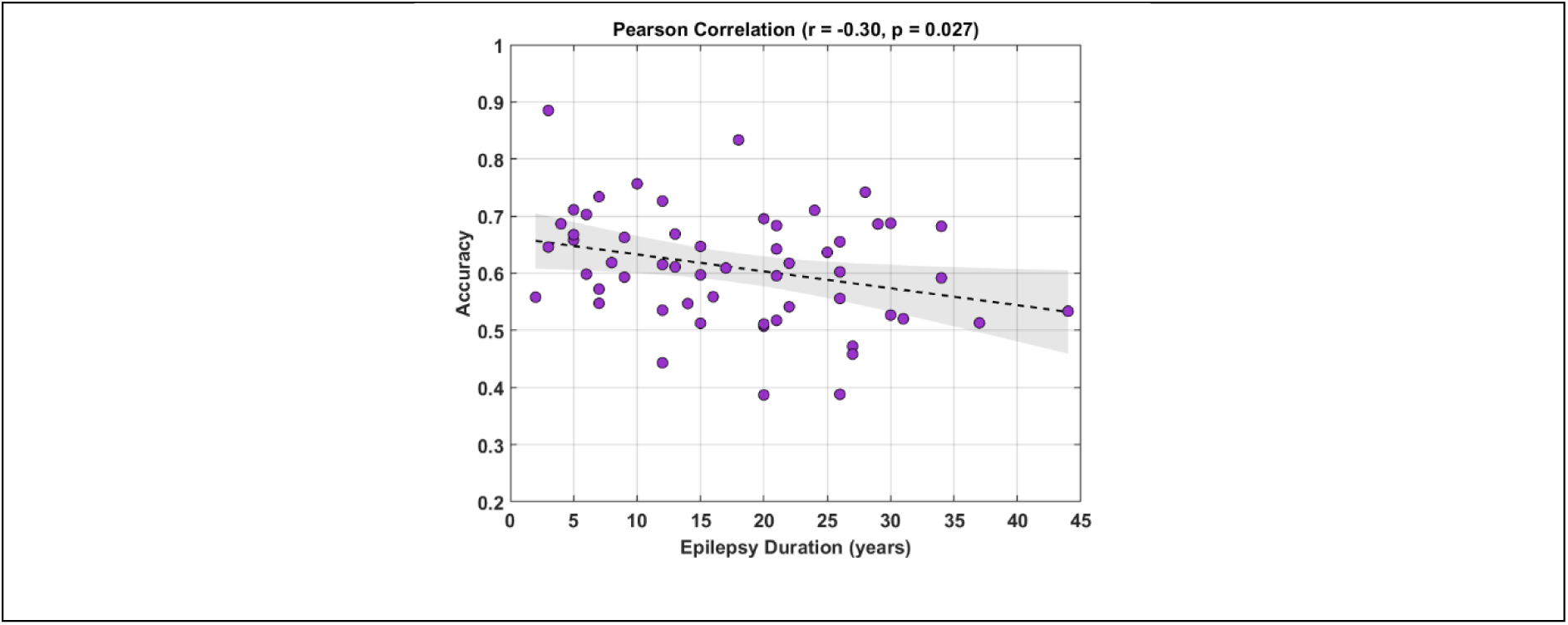
Time with epilepsy makes epileptogenic network less discernible. Each point represents one independently held-out patient evaluated using the LMFIT method. The dashed line shows the linear regression fit, and the shaded region represents its 95% confidence interval.

## Discussion

This study benchmarked 13 directed connectivity estimators within a unified analytical framework across ground-truth seizure simulations and two independent clinical iEEG cohorts (HUP and Mater) to evaluate their localisation accuracy, directional fidelity, and cross-patient generalisability. Ground-truth benchmarking revealed that connectivity estimators not only vary widely in sensitivity and noise robustness, but also infer directly contradictory seizure propagation directions—both in controlled simulations and within individual patients. Across cohorts, higher-frequency bands (beta and gamma) carried the strongest discriminative information, while information-theoretic estimators exhibited greater inter-method consistency than frequency-domain approaches.

These findings build on our previous investigations of quantitative localisation and directional network organisation. Our earlier study of epileptiform features examined their generalisability across time and patients and demonstrated that discriminative performance depended on the features and evaluation setting [55]. Subsequently, we compared 13 directed connectivity estimators to investigate activity flowing into and out of the SOZ during interictal and ictal periods, respectively. Several estimators supported an interictal sink and an ictal source organisation, although the inferred directional patterns varied substantially across methods [4]. Independent work also supported an interictal sink organisation [23]. Our directed connectivity study also evaluated six node-level graph metrics within a random forest classification framework and identified eccentricity as the most informative feature for SOZ localisation [4]. Together, these studies established the potential of quantitative electrophysiological and network features while highlighting variability across analytical methods. This variability motivated the present comparison under a common framework, with additional controls, simulations and independent validation.

The present study advances previous work in three primary respects. First, biophysical simulations provided an explicit ground truth of SOZ identity and propagation dynamics against which estimators could be directly adjudicated—not only for localisation accuracy and noise robustness, but for whether they recover the true direction of seizure propagation versus reversed or spurious flows. Second, comparing 13 estimators from distinct mathematical families under identical pre-processing revealed that different metrics produce systematically contradictory source–sink profiles on identical recordings, resolving why prior studies have reported conflicting seizure propagation directions. Third, applying LOPO cross-validation across two independent clinical cohorts demonstrated that estimator rankings and discriminative network features generalise to previously unseen patients, confirming that these patterns reflect reproducible network properties rather than cohort- or patient-specific overfitting.

Across these evaluations, localisation performance depended substantially on the connectivity method. Differences became more pronounced as simulated noise increased. The relative performance of the estimators in the spiking simulation correlated with their performance in each clinical cohort, supporting the use of simulations for comparative directed connectivity evaluation [20]. The relative performance of the methods also agreed between the HUP and Mater cohorts. These findings extend previous demonstrations that directed connectivity and graph features can support machine learning-based SOZ localisation [4, 14].

While secondary to our ground-truth and directional findings, the more moderate clinical accuracies observed here should be interpreted in light of our stringent LOPO validation design. Whereas our previous directed connectivity study employed within-patient cross-validation [4], holding out entire patients at each iteration prevents patient-specific electrophysiological characteristics from leaking across training and test partitions [39]. Demonstrating consistent estimator rankings across unseen patients in two independent cohorts—and strong concordance with ground-truth simulations—supports cross-patient generalisability as an essential step toward translational clinical deployment. Although differences in classifiers, feature sets, and evaluation metrics preclude direct numerical comparison with our prior work, the reproducible separation of SOZ and NZ contacts supports these features as a quantitative complement to expert clinical interpretation [57].

In the clinical datasets, patient-level classification accuracies were more strongly correlated within the information-theoretic family than within the frequency-domain family. This suggests that information-theoretic estimators were more consistent in identifying which patients’ SOZ contacts were easier or harder to distinguish from NZ contacts. Positive correlations also occurred between estimators from different families, indicating that patient-level performance could vary similarly across methods based on different theoretical principles. This observation is consistent with previous time-series benchmarking showing that methods from different theoretical frameworks can exhibit similar empirical behaviour [45].

Beta and gamma features provided better SOZ localisation than lower frequency features, with beta performing best in the spiking simulation and gamma performing best across the combined clinical cohorts. This is consistent with previous ictal SEEG findings identifying gamma band connectivity and beta and lower gamma band power as informative SOZ markers [31, 33], and with interictal studies linking gamma band network features to SOZ localisation [5, 32]. The difference in the best performing band may reflect the greater heterogeneity of human seizure dynamics compared with the simulation.

In contrast, graph-feature rankings were more dependent on the dataset. IS performed best in spiking simulation, while ECC and BC also showed comparatively strong performance. In the real datasets, the five features produced substantially overlapping accuracy distributions, with only a modest advantage for IS and OS. This differs from our previous study, in which eccentricity was the most informative localisation feature [4], and indicates that graph-feature utility depends on the network construction and analytical setting. Strength measures summarise weights directly incident on a node, whereas ECC and BC depend on paths extending across the sampled network. Electrode sampling can therefore affect these measures differently. Previous iEEG research has demonstrated greater reliability of node strength than BC under progressive electrode removal [58], while recording reference and connectivity estimation can also alter graph properties. Differences in frequency representation, classification procedures and electrode sampling may consequently contribute to the contrasting rankings. The present findings support independent clinical validation of graph features selected in simulations and caution against assuming a universal hierarchy of node metrics.

Beyond spatial localisation, a central contribution of this work is demonstrating that the inferred directionality of SOZ contacts depends critically on the connectivity estimator, with different metrics yielding directly contradictory results. In the clinical cohorts, ANM and CCE characterised SOZ contacts as net transmitters (sources) of activity, aligning with predominant ictal outflow reported previously [4], whereas PDC, DTF, and LMFIT characterised the exact same SOZ contacts as net receivers (sinks), consistent with reports of elevated inward connectivity in epileptogenic regions [35], [23, 39]. Crucially, evaluating these estimators against our ground-truth spiking simulation—where true seizure initiation and outward wavefront propagation are known by design—exposes which metrics recover the true directional flow versus which invert it: while ANM, GC, DC, RECI, PSI, and CCE captured net outflow consistent with ground-truth SOZ driving, LMFIT, DTF, PDC, IGCI, and CDS inferred net inflow despite high SOZ classification accuracy. Moreover, the strong inverse correlation between ANM and LMFIT across all 66 patients (*r* = −0.940) confirms that these contradictions reflect systematic directional inversions within individual patients rather than minor group-level shifts, echoing the sensitivity of undirected networks to estimator choice.

Several mathematical and physiological differences between estimator families likely explain why information-theoretic metrics inferred net SOZ outflow whereas frequency-domain MVAR estimators and LMFIT inferred net SOZ inflow. First, four of the information-theoretic estimators (ANM, IGCI, CDS, and RECI) infer directionality from instantaneous, zero-lag nonlinear asymmetries in signal distributions and regression residuals rather than lagged temporal predictability [17, 43–46]. Because ictal onset produces pronounced amplitude and signal-to-noise surges in SOZ relative to NZ channels, high-SNR SOZ activity predicts lower-amplitude NZ activity with lower relative error than the reverse, biasing instantaneous nonlinear metrics toward outward flow. Second, lagged linear autoregressive estimators (PDC, DTF, GC, and LMFIT) depend on linear predictability and innovation variance: the chaotic, broadband low-voltage fast activity typical of seizure onset increases internal unpredictability (residual variance) within the SOZ, which—together with row/column normalisation in spectral MVAR formulations—can attenuate apparent SOZ outflow and invert inferred causality toward a sink-like profile [17–19]. Third, whereas the information-theoretic methods were computed pairwise, multivariate MVAR models jointly condition on all channels simultaneously; when multiple SOZ contacts discharge synchronously, conditioning on adjacent SOZ channels partials out shared outgoing variance while preserving convergent inputs from surrounding regions. Together, these estimator-specific sensitivities explain how opposing directional profiles can emerge from identical ictal recordings.

This methodological dependence also helps to integrate directional network organisation with localisation performance. Our findings showed that methods discriminating SOZ from NZ more effectively were those that captured a clearer directional distinction between the two groups, irrespective of whether the SOZ was characterised as a source or a sink. Larger absolute net flow relative to SOZ were associated with better performance under patient level LOPO KNN validation, while weaker directional distinctions were associated with poorer discrimination. The localisation information therefore appears to reside in how clearly an estimator differentiates the directional roles of SOZ and NZ, rather than in a particular direction of flow. This extends previous demonstrations of the predictive value of directed connectivity derived graph features [14] and source–sink connectivity metrics [23], suggesting that both inward dominant and outward dominant representations can provide useful localisation information. It also offers a complementary explanation for differences among estimators: methods may assign contrasting network roles to the SOZ while still capturing a distinction that supports its spatial identification.

The associations with epilepsy duration connect this network perspective to clinical variation. Longer epilepsy duration was associated with lower localisation accuracy and reduced SOZ–NZ net-flow separation. Considered alongside the relationship between directional distinction and classification performance, these observations suggest that variation in the separation of SOZ and NZ network roles may be relevant to differences in localisation difficulty across patients. This observation is compatible with previous iEEG findings associating longer epilepsy duration with greater connectivity abnormalities [36], and could be interpreted as a possible “blurring of the boundaries” between SOZ and NZ as abnormal brain networks become more widespread over time. This framework provides a basis for investigating how disease history influences the distinctiveness of epileptogenic network organisation, alongside epilepsy aetiology, anatomical sampling and treatment history. Non-invasive methods such as fMRI and MEG could provide a complementary means of applying directional connectivity approaches in patients with epilepsy to further investigate this domain. Importantly, these non-invasive methods would allow for longitudinal study within individuals, to establish how directional connectivity profiles evolve. This could help address unanswered questions in drug-resistant epilepsy, not only for refinement of quantitative SOZ localisation, but also investigation of how progressive brain network abnormalities relate to seizure burden and epilepsy comorbidities.

Several limitations should be considered. Clinical SOZ labels provide an operational reference for seizure onset but inevitably vary with electrode sampling and subjective nature of expert interpretation. Choice of anatomic sampling electrode placement is an inherent source of bias in every iEEG case. Simulations supplied known SOZ labels and controllable dynamics, but classification against these labels does not demonstrate recovery of every true connection in the simulated network. Moreover, the simulated signals and additive noise could not reproduce the full complexity of human seizures or clinical recording artefacts. The HUP and Mater cohorts differed in size, recording modality, anatomical sampling and patient characteristics, and the small Mater cohort limited the precision of independent validation and subgroup analyses. The comparison also used predefined frequency bands, a fixed MVAR order, one KNN configuration and one time-domain estimator. Relative performance may change with alternative parameters, referencing schemes or classifiers. Finally, patient-level correlations between method accuracies do not demonstrate equivalent connectivity estimates, and strength correlations are partly influenced by shared edges. Future work should test the identified features prospectively in larger independent cohorts, examine their relationship with surgical outcomes and resection data, and evaluate robustness across analytical settings. More temporally resolved analyses and explicit separation of directional pathways would clarify how the observed network roles evolve during seizure onset and propagation.

## Conclusion

This study establishes that directed connectivity biomarkers derived from ictal iEEG are shaped jointly by the connectivity estimator, spectral range and network representation. Evaluation under a matched analytical framework showed that methodological choices cannot be treated as interchangeable and must be validated across both controlled and clinically heterogeneous data. The reproducibility observed for LMFIT identifies it as a promising basis for patient level SOZ localisation, while the frequency and graph analyses demonstrate that biomarker performance depends on how directional interactions are represented. The directional findings further indicate that epileptogenic tissue cannot be adequately characterised using a simple source and sink distinction. SOZ contacts may receive dominant network input while retaining clinically relevant pathways through which activity is transmitted to surrounding regions. Directed connectivity should therefore be considered both a localisation tool and a means of characterising seizure network organisation. Collectively, this work provides a comparative foundation for developing interpretable and externally validated network biomarkers that may ultimately allow further progress to be made on our understanding of epileptogenic networks and relevance to choice of optimal clinical therapies.

## Acknowledgments

We thank the Mater Foundation and Mater Research Institute for supporting this study. HKR was supported by a Mater Betty McGrath Health Care Delivery and Innovation Seeding Grant (3592) and a Queensland Health Clinical Research Fellowship (2025003213).

## Data and Code Availability

The model simulation codes are available by Liou, 2019; copy archived at https://github.com/jyunyouliou/LAS-Model. HUP dataset can be found at https://openneuro.org/datasets/ds004100/versions/1.1.3. The code we developed for this work can be found at https://github.com/HamidKarimi-Rouzbahani/Ground-truth-comparison-of-connectivity-methods.

## Ethics Statement

The University of Queensland Research Ethics and Integrity granted an exemption from human research ethics review for the secondary analysis of externally collected, de-identified HUP human data (2026/HE012518). This project and the use of Mater dataset was approved by Mater Human Research Ethics Committee under a Waiver of Consent (HREC/MML/92845).

## Author contributions

**Mingkan Shen**: Conceptualization; Data curation; Formal analysis; Investigation; Methodology; Software; Validation; Visualization; Writing – original draft; Writing – review & editing. **Arash Kahrom:** Data curation and review of final manuscript. **Aileen McGonigal**: Conceptualization; Data curation; Funding acquisition; Supervision; Writing – review & editing. **Hamid Karimi-Rouzbahani**: Conceptualization; Formal analysis; Validation; Writing – review & editing.

## Notes

### Competing Interest Statement

The authors have declared no competing interest.

