## Supplementary Materials for "Ground truth comparison of connectivity methods reveals contradictory directions of seizure propagation"


**Mingkan Shen[1,2], Arash Kahrom[1], Aileen McGonigal[1–3*], Hamid Karimi – Rouzbahani[1–3*]**

**1. Epilepsy Unit, Mater Hospital, South Brisbane, Australia**

**2. Mater Research Institute, University of Queensland, South Brisbane, Australia**

**3. Queensland Brain Institute, University of Queensland, St Lucia, Australia**

*** Joint last authors.**

**† Correspondence: h.karimi-rouzbahani@uq.edu.au**


#### Table:

Supplementary Table 1. Details of clinical information for HUP dataset

| Age | Sex | Hand | Outcome | Engel | Therapy | Implant | Resection target | Lesion status | Onset age |
|---|---|---|---|---|---|---|---|---|---|
| **40-49** | F | R | F | 3A | ABLATION | SEEG | FRONTAL | n/a | 10-19 |
| **20-29** | M | L | S | 1D | RESECTION | ECOG | FRONTAL | LESIONAL | 0-9 |
| **30-39** | M | R | S | 1B | RESECTION | ECOG | TEMPORAL | LESIONAL | 0-9 |
| **30-39** | M | L | S | 1B | RESECTION | ECOG | FRONTOPARIETAL | NON-LESIONAL | 10-19 |
| **20-29** | F | L | S | 1C | RESECTION | ECOG | TEMPORAL | LESIONAL | 0-9 |
| **50-59** | F | L | F | 4A | RESECTION | ECOG | TEMPORAL | NON-LESIONAL | 50-59 |
| **40-49** | F | L | F | 2C | RESECTION | ECOG | TEMPORAL | NON-LESIONAL | 30-39 |
| **50-59** | F | R | S | 1A | RESECTION | ECOG | TEMPORAL | LESIONAL | 30-39 |
| **20-29** | F | L | F | 2A | RESECTION | ECOG | TEMPORAL | NON-LESIONAL | 10-19 |
| **20-29** | M | L | S | 1D | RESECTION | ECOG | FRONTAL | LESIONAL | 10-19 |
| **30-39** | F | L | S | 1D | RESECTION | ECOG | TEMPORAL | LESIONAL | 0-9 |
| **20-29** | M | n/a | S | 1B | RESECTION | ECOG | TEMPORAL | LESIONAL | 20-29 |
| **40-49** | F | R | S | 1B | RESECTION | ECOG | TEMPORAL | NON-LESIONAL | 20-29 |
| **30-39** | F | n/a | S | 1D | RESECTION | ECOG | TEMPORAL | NON-LESIONAL | 30-39 |
| **30-39** | M | R | S | 1A | RESECTION | ECOG | TEMPORAL | LESIONAL | 20-29 |
| **40-49** | F | L | S | 1B | RESECTION | ECOG | TEMPORAL | NON-LESIONAL | 20-29 |

| | | | | | | | | | |
|---|---|---|---|---|---|---|---|---|---|
| **30-39** | M | R | S | 1A | RESECTION | ECOG | TEMPORAL | NON-LESIONAL | 0-9 |
| **40-49** | F | R | S | 1B | RESECTION | ECOG | TEMPORAL | NON-LESIONAL | 20-29 |
| **20-29** | F | R | F | 3A | ABLATION | SEEG | FRONTAL | LESIONAL | 0-9 |
| **40-49** | F | n/a | F | 3A | ABLATION | ECOG | MESIOTEMPORAL | NON-LESIONAL | 20-29 |
| **50-59** | F | R | S | 1A | ABLATION | SEEG | MESIOTEMPORAL | LESIONAL | 40-49 |
| **30-39** | M | L | S | 1A | RESECTION | SEEG | TEMPORAL | LESIONAL | 10-19 |
| **30-39** | M | n/a | S | 1A | RESECTION | ECOG | TEMPORAL | LESIONAL | 30-39 |
| **20-29** | F | n/a | S | 1A | ABLATION | ECOG | MESIOTEMPORAL | NON-LESIONAL | 22 |
| **40-49** | F | L | S | 1B | ABLATION | SEEG | MFL | NON-LESIONAL | 20-29 |
| **50-59** | F | L | F | 3A | ABLATION | SEEG | MESIOTEMPORAL | NON-LESIONAL | 40-49 |
| **30-39** | M | n/a | S | 1B | RESECTION | SEEG | FRONTAL | LESIONAL | 0-9 |
| **30-39** | M | R | F | 2A | ABLATION | SEEG | MESIOTEMPORAL | NON-LESIONAL | 30-39 |
| **30-39** | M | L | F | 4A | ABLATION | SEEG | MESIOTEMPORAL | LESIONAL | 20-29 |
| **20-29** | M | L | S | 1A | ABLATION | SEEG | PARIETAL | LESIONAL | 0-9 |
| **40-49** | F | L | S | 1B | ABLATION | SEEG | MESIOTEMPORAL | NON-LESIONAL | 20-29 |
| **30-39** | M | R | S | 1C | ABLATION | SEEG | MESIOTEMPORAL | NON-LESIONAL | 10-19 |
| **30-39** | M | n/a | S | 1D | ABLATION | SEEG | MESIOTEMPORAL | LESIONAL | 10-19 |
| **30-39** | M | n/a | S | 1D | RESECTION | SEEG | TEMPORAL | LESIONAL | 0-9 |
| **10-19** | M | n/a | S | 1A | RESECTION | SEEG | TEMPORAL | NON-LESIONAL | 0-9 |
| **20-29** | M | n/a | S | 1A | ABLATION | SEEG | TEMPORAL | LESIONAL | 10-19 |
| **10-19** | M | R | S | 1B | ABLATION | SEEG | INSULAR | LESIONAL | 0-9 |
| **30-39** | M | R | F | 2A | ABLATION | SEEG | MFL | NON-LESIONAL | 0-9 |
| **30-39** | M | R | F | 3A | ABLATION | SEEG | INSULAR | NON-LESIONAL | 0-9 |
| **40-49** | F | n/a | S | 1A | RESECTION | SEEG | TEMPORAL | NON-LESIONAL | 10-19 |
| **30-39** | F | n/a | F | 3A | ABLATION | SEEG | MESIOTEMPORAL | NON-LESIONAL | 10-19 |
| **40-49** | F | L | S | 1D | ABLATION | SEEG | MESIOTEMPORAL | NON-LESIONAL | 10-19 |
| **30-39** | F | L | S | 1D | ABLATION | SEEG | MESIOTEMPORAL | LESIONAL | 10-19 |
| **20-29** | M | n/a | F | 3A | RESECTION | SEEG | TEMPORAL | LESIONAL | 0-9 |

| | | | | | | | | | |
|---|---|---|---|---|---|---|---|---|---|
| **50-59** | M | L | F | 2A | ABLATION | SEEG | FRONTAL | NON-LESIONAL | 0-9 |
| **20-29** | F | L | F | 2A | ABLATION | SEEG | FRONTAL | NON-LESIONAL | 0-9 |
| **20-29** | F | R | S | 1A | RESECTION | SEEG | TEMPORAL | LESIONAL | 10-19 |
| **40-49** | F | R | S | 1A | RESECTION | SEEG | TEMPORAL | NON-LESIONAL | 0-9 |
| **20-29** | F | L | F | 3A | RESECTION | SEEG | FRONTAL | LESIONAL | 10-19 |
| **20-29** | F | L | S | 1A | ABLATION | SEEG | FRONTAL | LESIONAL | 0-9 |
| **30-39** | F | L | F | 3A | ABLATION | SEEG | TEMPORAL | LESIONAL | 10-19 |
| **30-39** | M | L | S | 1A | ABLATION | SEEG | MESIOTEMPORAL | LESIONAL | 0-9 |
| **20-29** | M | n/a | F | 2A | ABLATION | SEEG | MESIOTEMPORAL | NON-LESIONAL | 10-19 |
| **20-29** | F | L | F | 3A | RESECTION | SEEG | FRONTAL | LESIONAL | 0-9 |
| **20-29** | M | L | F | 3A | RESECTION | SEEG | MESIOTEMPORAL | NON-LESIONAL | 10-19 |

Supplementary Table 2. Details of clinical information for Mater dataset.

| Age | Sex | Hand | Outcome | Engel | Therapy | Implant | Resection target | Lesion status | Onset age |
|---|---|---|---|---|---|---|---|---|---|
| **10-19** | M | R | F | 2 | RESECTION | SEEG | FRONTAL | NON-LESIONAL | 0-9 |
| **40-49** | M | R | S | 1B | RESECTION | SEEG | TEMPORAL | NON-LESIONAL | 20-29 |
| **30-39** | F | R | S | 1A | ABLATION | SEEG | TEMPORAL | NON-LESIONAL | 20-29 |
| **10-19** | M | R | S | 1A | ABLATION | SEEG | TEMPORAL | LESIONAL | 10-19 |
| **20-29** | M | R | n/a | n/a | NO SURGERY | SEEG | TEMPORAL | NON-LESIONAL | 20-29 |
| **10-19** | M | R | F | 3 | ABLATION | SEEG | INSULO-OPERCULAR | NON-LESIONAL | 0-9 |
| **40-49** | M | L | S | 1B | RESECTION | SEEG | INSULO-OPERCULAR | NON-LESIONAL | 10-19 |
| **30-39** | M | L | F | 2 | RESECTION | SEEG | TEMPORAL | LESIONAL | 20-29 |
| **20-29** | F | R | S | 1A | RESECTION | SEEG | TEMPORAL | NON-LESIONAL | 0-9 |
| **20-29** | M | R | n/a | n/a | NO SURGERY | SEEG | MULTI-LOBAR | LESIONAL | 10-19 |

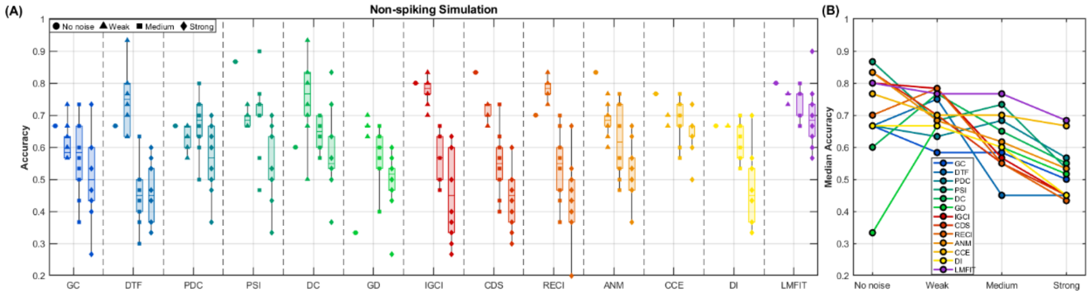


**Supplementary Figure 1. Classification performance of 13 directed connectivity methods under four noise conditions in the non-spiking simulation.** (A) Distribution of classification accuracies across the directed connectivity methods and noise conditions. Box plots show the variability across 10 independent realisations for each noisy condition. (B) Median classification accuracy of each directed connectivity method across the four noise conditions. Raw denotes the original simulation without added noise, while weak, medium and strong noise correspond to **100, 10 and 0 dB**, respectively.

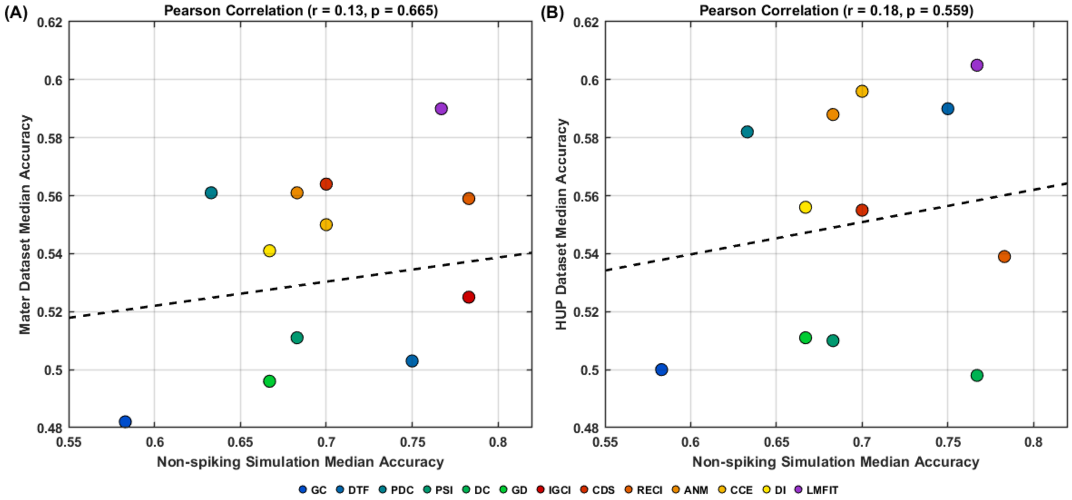


**Supplementary Figure 2. Cross dataset consistency in the classification performance of the 13 directed connectivity methods.** Figure 2(A) compares non-spiking simulation with the Mater dataset and Figure 2(B) compares non-spiking simulation with the HUP dataset. Each point represents the median accuracy of one directed connectivity method. Dashed lines show the corresponding linear regression fits. Pearson correlation coefficients and p values are reported above each panel.

### Supplementary Text 1:

#### Dataset Dependence of Graph Theoretical Features

The relative performance of the five graph theoretical features differed between the spiking simulation and the real datasets. As shown in Supplementary Figure 3, IS achieved the highest overall median classification accuracy in the simulation. ECC also performed relatively well, whereas OS and BC showed comparatively lower median accuracies. Performance within each graph feature varied across the 13 directed connectivity methods.

In the combined HUP and Mater datasets, the accuracy distributions of the five graph features showed greater overlap (Supplementary Figure 3). IS and OS achieved slightly higher overall performance than CC, ECC and BC, although the differences in their median accuracies were relatively small. The ranking observed in the simulation was therefore not fully preserved in the real datasets. In particular, the comparatively strong performance of ECC in the simulation was not reproduced in the real data.

Pairwise Bayes factor comparisons further demonstrated differences between the simulated and real data results. In the simulation (Supplementary Figure 3 (C)), IS differed from OS, CC and BC with Bayes factors of 84.84, 99.19 and 135.0, respectively, but showed weaker evidence of a difference from ECC ($BF = 0.59$). Strong evidence was also observed for differences between ECC and OS ($BF = 200.5$), CC ($BF = 1397$) and BC ($BF = 145.7$). In the real datasets (Supplementary Figure 3 (D)), IS and OS showed little evidence of a difference from each other or from CC. However, IS differed from ECC and BC with Bayes factors of 286.5 and 18.63, respectively, while OS differed from ECC and BC with Bayes factors of 4480 and 341.9. Overall, IS remained among the strongest-performing graph features across both the simulated and clinical datasets, whereas the relative performance of the remaining features was dataset dependent.

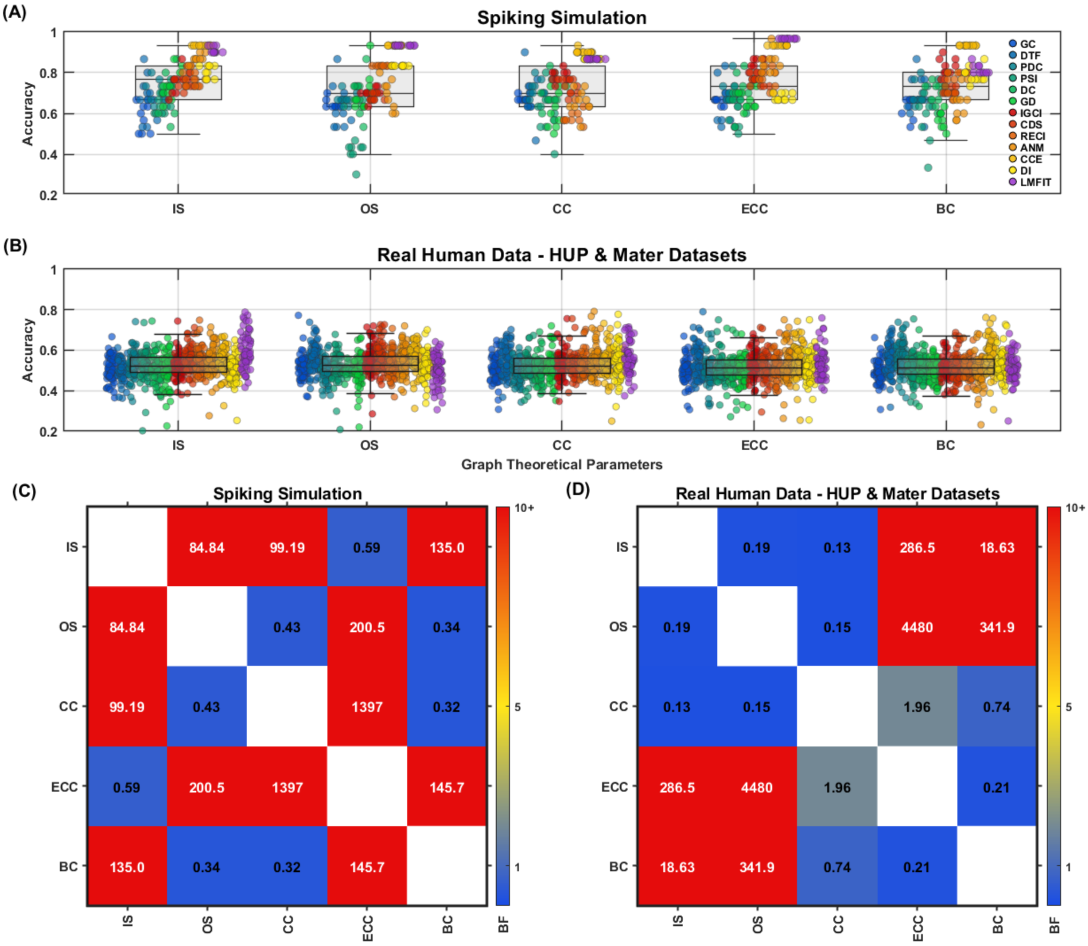


**Supplementary Figure 3. Classification performance and pairwise Bayes factor comparisons of individual graph theoretical features in the simulated and real datasets.** (A) Accuracy distributions for IS, OS, CC, ECC and BC in the spiking simulation under the weak noise condition. (B) Patient level accuracy distributions for the five graph features in the combined HUP and Mater datasets. Points are coloured according to the directed connectivity method, and box plots summarise performance across methods and observations. (C) Pairwise Bayes factor comparisons between graph features in the simulation. (D) Corresponding comparisons in the combined real datasets. Each matrix cell reports the Bayes factor for the corresponding pairwise comparison.

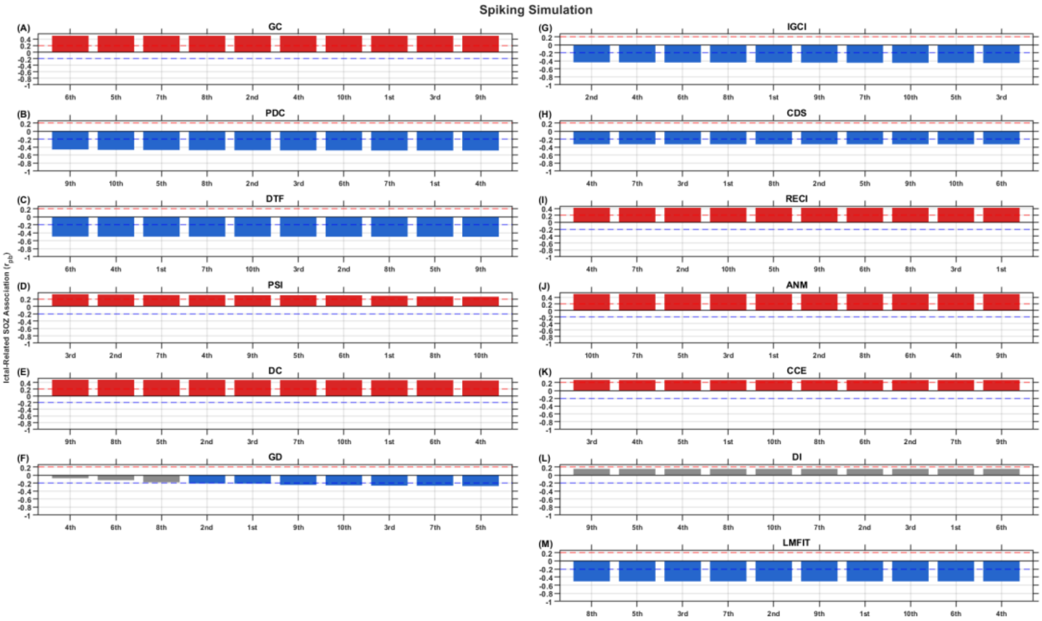


**Supplementary Figure 4. Ictal-related directional flow associations across 13 directed connectivity methods in the spiking simulation under the weak noise condition.** Panels A-F show GC, PDC, DTF, PSI, DC and GD, respectively, panels G-L show IGCI, CDS, RECI, ANM, CCE and DI, and panel M shows LMFIT. Each bar represents the point biserial association $r_{pb}$ between SOZ classification and net directional flow calculated from ictal Broad band connectivity for one of 10 independent noise realisations at 100 dB SNR. Noise realisations are sorted independently within each panel in descending order of their association coefficients, with horizontal axis labels identifying the corresponding realisation. Positive and negative coefficients indicate relatively stronger source like and sink like roles of SOZ channels compared with NZ channels, respectively. Red, blue and grey bars indicate coefficients above 0.20, below −0.20 and between these values, respectively. Dashed lines mark $r_{pb} = \pm 0.20$.

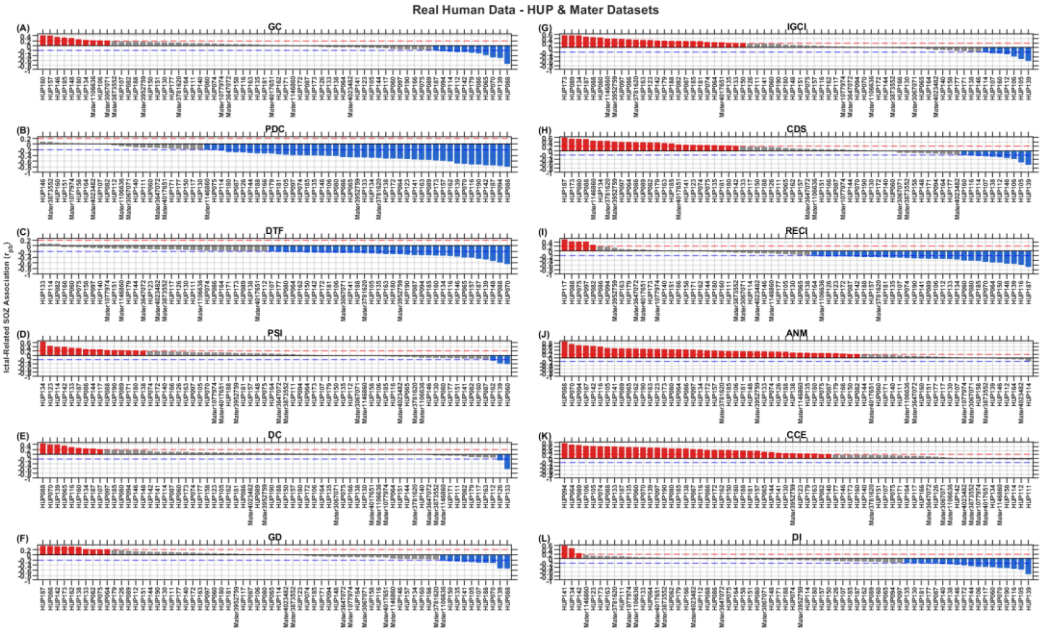



**Supplementary Figure 5. Patient level ictal-related directional flow associations across 12 directed connectivity methods in the combined HUP and Mater datasets.** Panels A-F show GC, PDC, DTF, PSI, DC and GD, respectively, while panels G-L show IGCI, CDS, RECI, ANM, CCE and DI. Each bar represents the point biserial association $r_{pb}$ between SOZ classification and net directional flow for one patient, calculated from ictal Broad band connectivity. The 56 HUP and 10 Mater patients are sorted independently within each panel in descending order of their association coefficients. For Mater patients with multiple seizures, coefficients were averaged across seizures to obtain one patient level estimate. Positive and negative coefficients indicate relatively stronger source like and sink like roles of SOZ channels compared with NZ channels, respectively. Red, blue and grey bars indicate coefficients above 0.20, below −0.20 and between these values, respectively. Dashed lines mark $r_{pb} = \pm 0.20$.

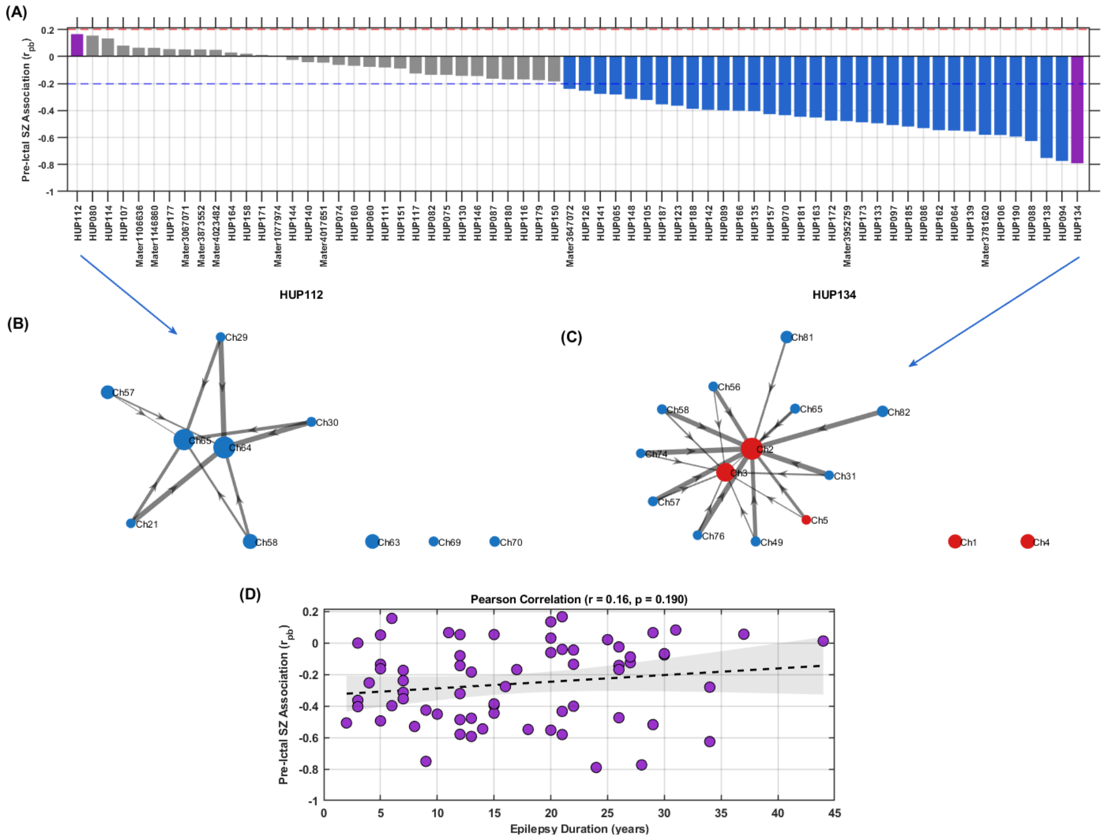


**Supplementary Figure 6. Pre-ictal directional flow organisation and its association with epilepsy duration in the HUP and Mater dataset.** (A) Patient specific point biserial associations between channel classification and pre-ictal net directional flow. Negative coefficients indicate a relatively stronger sink like role of SOZ channels compared with NZ channels. The dashed lines at ($r_{pb} = 0.20$) and ($r_{pb} = -0.20$) indicate the thresholds used to categorise directional associations. Purple bars identify HUP112 and HUP134, which had the highest and most negative association coefficients, respectively. (B, C) Signed, normalised LMFIT networks for HUP112 and HUP134, representing the two extremes of the patient level distribution in panel A. Red and blue nodes represent SOZ and NZ channels, respectively, and arrows indicate retained directed connections. (D) Association between epilepsy duration and the patient-specific pre-ictal SOZ association coefficient. Each point represents one patient. The dashed line shows the linear regression fit, and the shaded area represents the 95% confidence interval.

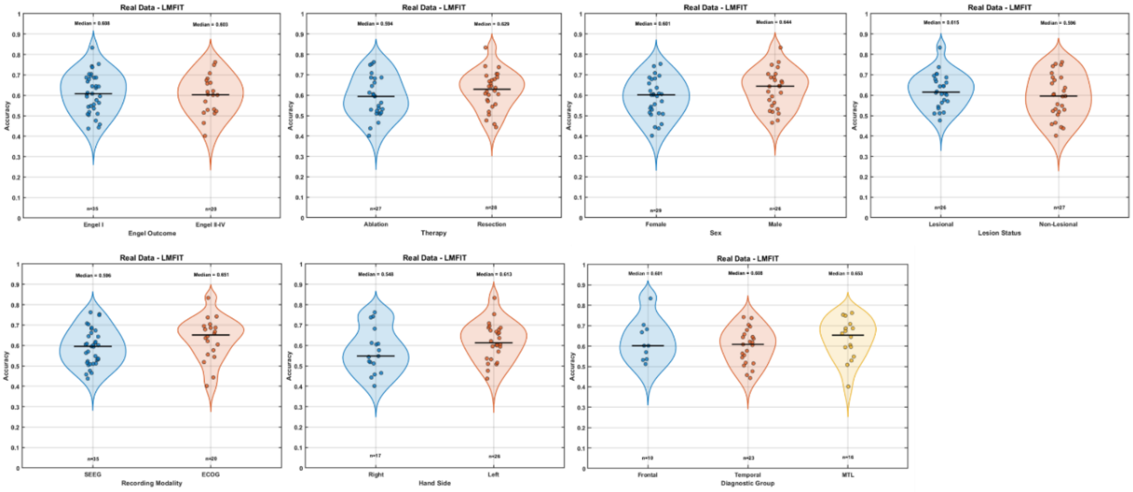


**Supplementary Figure 7. Patient level LMFIT classification performance across clinical and demographic groups.** From top left to bottom right, patients are grouped according to Engel outcome, therapy, sex, lesion status, recording modality, hand side and diagnostic. Each point represents the accuracy of one independently held-out patient under leave one patient out cross validation. Violin plots show the distribution of accuracy within each group, black horizontal lines indicate group medians, and sample sizes are reported below the distributions. Bayes factors for comparisons between epilepsy duration groups are shown above the corresponding panel.

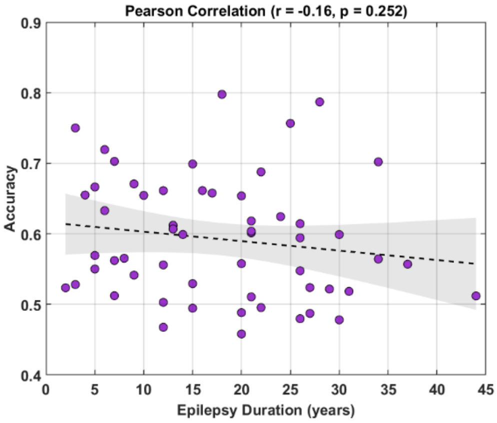


**Supplementary Figure 8. Time with epilepsy makes epileptogenic network less discernible.** Each point represents one independently held-out patient evaluated using the ANM method. The dashed line shows the linear regression fit, and the shaded region represents its 95% confidence interval.
